# Transient and persistent heterogeneity in iron indices during abstinence in alcohol use disorder: genetic and clinical associations

**DOI:** 10.64898/2026.12.03.26368889

**Authors:** Yonwoo Jung, Pei-Hong Shen, Melanie Schwandt, Avery Arsenault, Nancy Diazgranados, David Goldman

## Abstract

Iron indices are heterogeneous among patients with alcohol use disorder, but how much of this heterogeneity persists during abstinence is unclear. In this observational cohort study, we analyzed 2,419 participants, including 123 inpatients sampled on Days 2, 8 and 22. By Day 8, the interquartile range of transferrin saturation (TSAT) had narrowed to 32% of its Day-2 width, and Day-2 and Day-22 ranks were weakly correlated (ρ = 0.13). Ferritin declined more gradually and showed greater rank stability (ρ = 0.79). The number exceeding either iron-overload screening threshold fell from 62 (50%) on Day 2 to 34 (28%) on Day 8, when 32 exceeded only the ferritin threshold. Four polygenic scores (PGS) were associated with their admission indices, and each IL6 rs1800795 C allele with 26% higher C-reactive protein (CRP; q = 0.03); no PGS was associated with recovery velocity after correction; power was limited. The interpretation of an iron index in alcohol use disorder therefore depends on when in abstinence it is measured.

---

Heavy alcohol consumption has long been associated with abnormal iron storage [1]. The iron-regulatory hormone hepcidin [2,3] is suppressed by alcohol [4,5], although whether this raises body iron mainly through intestinal absorption or through release from stores is unresolved [6–9], and alcohol also impairs heme synthesis in erythroid precursors, which can lead to sideroblastic anemia [10]. Iron that accumulates in tissues can accelerate injury to the liver and potentially other organs through oxidative stress [11], and elevated iron indices in drinkers [12–16] can mimic hereditary hemochromatosis [12,14], for which ferritin and transferrin saturation (TSAT) are the usual screening indices. Studies of these indices conflict, reporting iron overload with elevated TSAT [13–16], iron deficiency or normocytic anemia [17], or no consistent direction [15,18]. Cohort composition, sampling time, liver disease and nutrition have all been proposed as explanations, but their relative contributions have not been resolved [15,18,19]. Most studies of iron metabolism in alcohol use disorder (AUD) are cross-sectional. A single blood draw cannot separate the level set by long-term heavy drinking from the rate at which indices recover, and the balance between the two depends on time since the last drink, which differs between cohorts and is rarely reported. Two studies can therefore disagree while both are correct, and separating level from rate requires repeated measurements in the same people, spaced closely enough to capture the slower process. In the inpatient program studied here, patients routinely receive an iron-containing multivitamin, and the fraction of oral iron absorbed depends on iron status and hepcidin [20–22], so recovery proceeds against ongoing iron intake.

Previous longitudinal studies of alcohol withdrawal documented changes in serum iron, ferritin and transferrin saturation, but involved small cohorts and primarily reported group-level trajectories [23–27]. How their relative recovery kinetics differ within individuals, and how these differences affect threshold classification during abstinence, remains incompletely quantified. Large population resources cannot readily address this question: the UK Biobank standard biochemistry panel contains no iron indices [28,29], and All of Us provides electronic health records rather than protocol-scheduled iron panels during abstinence [30]. Here, we analyzed a 2,419-participant NIAAA cohort combining cross-sectional phenotyping with protocol-scheduled serial measurements during inpatient abstinence, including 123 participants with complete three-point data (Days 2, 8 and 22) and larger subsets with two draws (Extended Data Fig. 1). We estimated recovery velocity separately for Days 2–8 and Days 8–22, asked whether the between-patient spread of each index at admission persists during abstinence, compared the relative recovery of TSAT and ferritin within participants, and asked how measurement timing affects threshold classification and whether genetic variation, assessed using PGS for CRP and four iron traits, the IL6 rs1800795 promoter variant [31] and four other candidate variants, including HFE variants, one of which (H63D) was previously associated with TSAT in this cohort [13,32], is associated with index level, recovery rate, or neither.

## RESULTS

### Upper-tail expansion of iron and inflammatory distributions in AUD

In non-treatment-seeking participants, sampled at an outpatient visit (Day 1), mean serum iron and TSAT were equivalent in AUD and controls within ±0.2 s.d. (two one-sided tests, P = 0.009 and 0.029; Cohen’s d = 0.07 and 0.09; Anderson–Darling P = 0.34 and 0.23) [33,34], with variance ratios of 1.06 (95% CI 0.85–1.33) and 1.15 (0.88–1.49) and no difference at the 50th, 90th or 95th percentile [35], which is inconsistent with group differences of the size usually reported.

Ferritin and CRP did differ (Fig. 1a–c; Anderson–Darling P < 0.001 for both), mainly in the upper tail: the ferritin difference rose from +38 ng/mL (95% CI +29 to +49) at the median to +93 (+35 to +170) at the 95th percentile, and the CRP difference from +0.65 mg/L (+0.40 to +0.90) to +5.0 (+0.9 to +7.6). Dispersion of both was greater in AUD (interquartile-range ratios 1.47, 1.23–1.76, and 1.58, 1.13–1.94), yet most AUD participants overlapped controls: 11% had ferritin and 9% had CRP above the control 95th percentile, against 5% expected.

**Figure 1:**
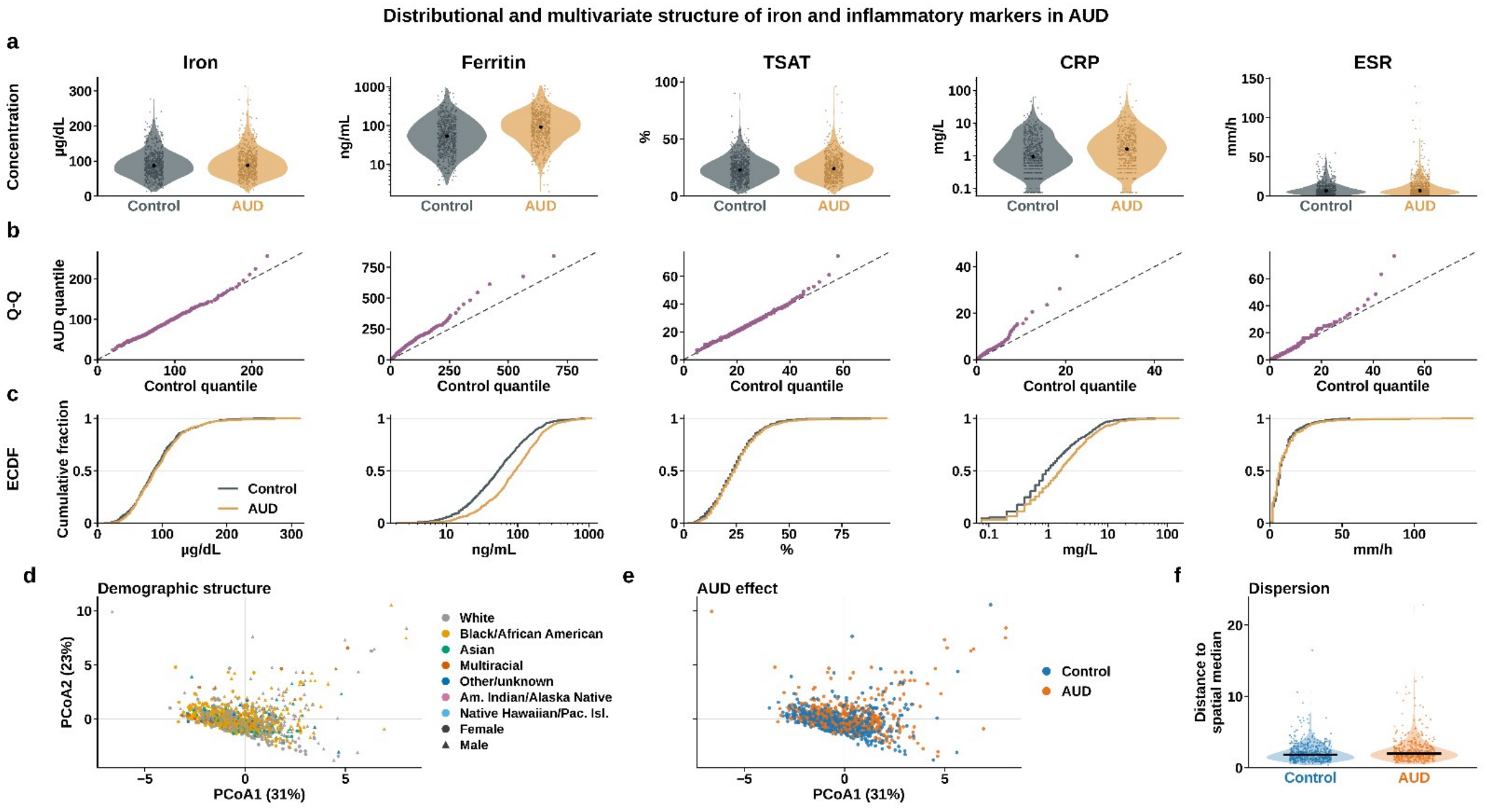
**Distributional and multivariate** structure of iron and inflammatory markers in alcohol use disorder. a–c, Day-1 distributions of serum iron (µg/dL), ferritin (ng/mL), transferrin saturation (%), C-reactive protein (CRP; mg/L) and erythrocyte sedimentation rate (ESR; mm/h) in participants with alcohol use disorder (AUD) and controls; CRP and ferritin are on log axes. a, Individual observations over a kernel density outline; the group median is marked. b, Quantile–quantile plots of AUD against control quantiles; the dashed line is the line of identity. c, Empirical cumulative distribution functions. Groups were compared with the two-sample Anderson–Darling test (version 1 statistic, 4,999 permutations): serum iron P = 0.34 (n = 665 control, 633 AUD); ferritin P < 0.001 (664, 630); transferrin saturation P = 0.23 (665, 633); CRP P < 0.001 (576, 485); ESR P = 0.09 (578, 715). CRP values below the detection limit were set to half the limit and ESR values above 140 mm/h to 140, which attenuates CRP differences. Equivalence tests, variance ratios and interquartile-range ratios are given in Results. d–f, Principal coordinates analysis of the Day-1 marker state (ferritin, serum iron, transferrin, transferrin saturation, CRP, ESR, ALT and AST; each standardized, Euclidean distance, classical multidimensional scaling), n = 1,049 participants with all eight markers. The first two axes explain 30.8% and 22.8% of variance; tests use the full distance matrix. d, Colored by self-reported race, with shape indicating sex; PERMANOVA marginal R² in a model of race, age and sex: race 0.016 (P = 0.012), age 0.020 (P < 0.001), sex 0.058 (P < 0.001). e, Colored by AUD status (control n = 572, AUD n = 477); AUD R² = 0.0045, P < 0.001, with sex 0.054, age 0.018 and race 0.016 in the same model. f, Distance of each participant to its group spatial median, the quantity tested by PERMDISP; bars mark group medians. AUD:control mean distance ratio 1.16, P < 0.001 (bootstrap 95% CI 1.06–1.26, 3,000 resamples). PERMANOVA and PERMDISP used 4,999 permutations. AUD is lifetime diagnosis throughout. Panels a–c are per-marker complete-case and d–f require all eight markers, so group sizes differ. Each participant contributes their first admission (Methods). All tests are two-sided.

### Greater multivariate dispersion with little centroid shift in AUD

In a joint analysis of iron, inflammatory and liver indices (Fig. 1d–f), AUD status accounted for 0.45% of the multivariate variation (PERMANOVA [36] R² = 0.0045, P < 0.001), less than sex (5.4%), age (1.8%) or self-reported race (1.6%), whereas within-group dispersion was greater in AUD (PERMDISP [37] P < 0.001; distance-to-spatial-median ratio 1.16, bootstrap 95% CI 1.06–1.26). Because PERMANOVA is sensitive to unequal dispersion, part of even this small centroid effect may reflect the difference in spread; AUD broadened the joint marker state more than it shifted it.

### Between-patient spread of transport iron is transient

The outpatient comparison does not describe patients entering treatment: among 970 treatment-seeking inpatients, 35% had TSAT above the control 95th percentile on Day 2 (median 34% versus 23% in controls). We therefore followed the between-patient spread of each index in the 123 participants with three draws (Fig. 2). TSAT exceeded the control 95^th^ percentile in 46 participants (37%) on Day 2 and in 4 (3%) on Days 8 and 22 (exact McNemar P = 5 × 10⁻¹²), its interquartile range narrowed to 0.32 of its Day-2 width (95% CI 0.22–0.44), and Day-2 values were only weakly related to Day-22 values (Spearman ρ = 0.13, 95% CI −0.06 to 0.31), although Day-8 values were related to them (ρ = 0.63, 0.50–0.74). Serum iron behaved in the same way (25%, 2% and 0%; ρ = 0.05 and 0.52). Ferritin exceeded the control 95th percentile in 39%, 33% and 24% of participants and retained rank (ρ = 0.79, 0.69–0.86; Supplementary Fig. 1), and CRP neither narrowed nor lost rank (12%, 13% and 9%; ρ = 0.59; n = 117). Between-patient differences in transport iron at admission were therefore largely transient, whereas those in ferritin and CRP persisted over three weeks.

**Figure 2:**
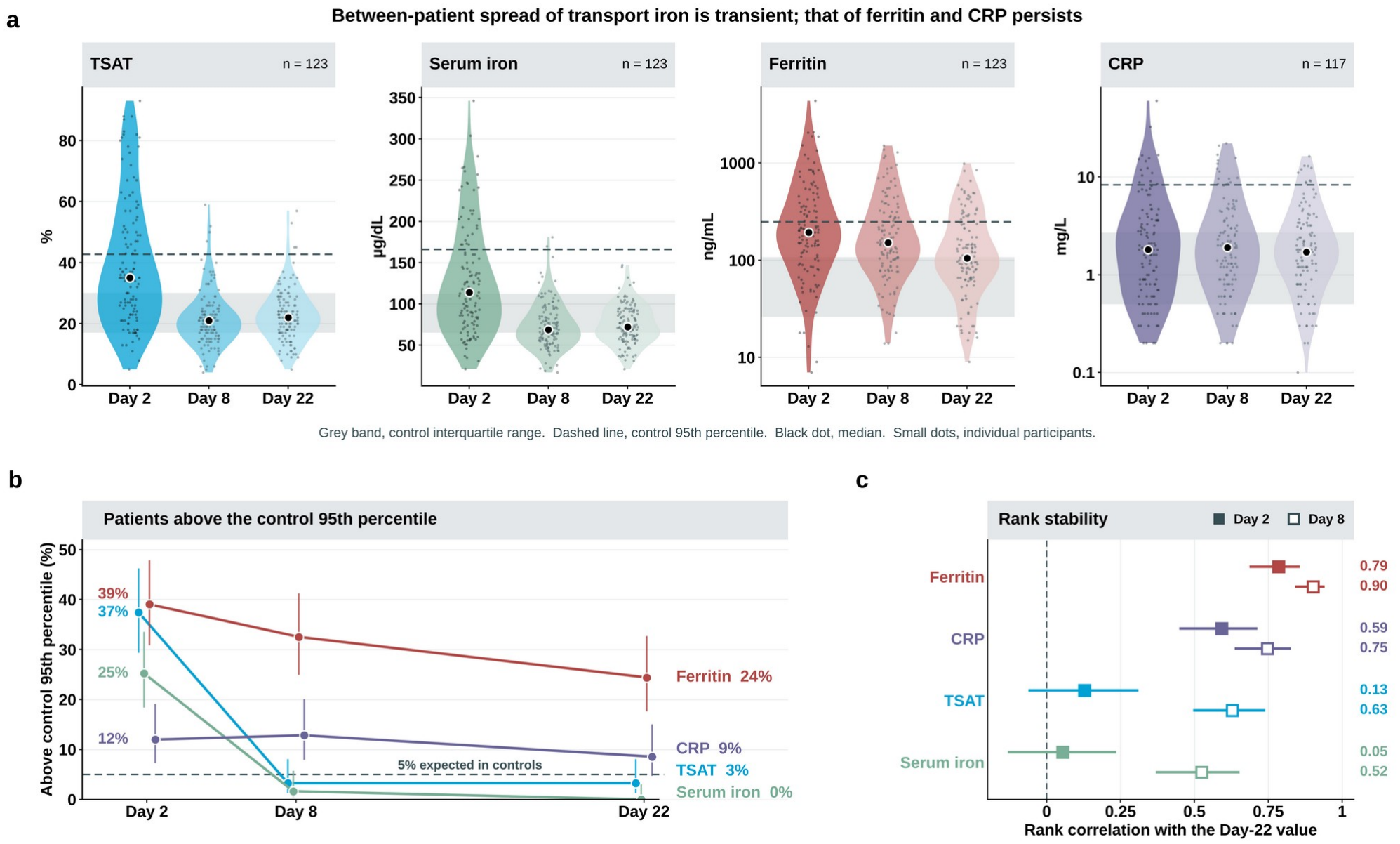
Between-patient spread of transport iron is transient, whereas that of ferritin and CRP persists. a, Distribution of each index on Days 2, 8 and 22 in the 123 participants with three draws (CRP, n = 117); ferritin and CRP are on log axes. Small dots are participants and black dots are medians. The grey band is the control interquartile range and the dashed line the control 95th percentile (Day-1 values; n = 665, 665, 664 and 551 controls for TSAT, serum iron, ferritin and CRP). b, Percentage of participants above the control 95th percentile (Wilson 95% CI); the dashed line marks the 5% expected in controls. c, Spearman correlation of the Day-2 value (filled squares) and the Day-8 value (open squares) with the Day-22 value (bootstrap 95% CI, 5,000 participant resamples). Exact McNemar test for the change in the proportion above the control 95th percentile between Days 2 and 8: TSAT P = 5 × 10⁻¹², serum iron P = 3 × 10⁻⁸, ferritin P = 0.02, CRP P = 1.0. All tests are two-sided, without correction for multiple comparisons.

### Divergent recovery timescales of transferrin saturation and ferritin

Serum iron fell at a median −6.67 µg/dL per day between Days 2 and 8 and then did not change (Days 8–22, +0.29 per day; n = 123; early versus late P = 7 × 10⁻¹⁴); TSAT fell at −2.33 percentage points per day and then changed by +0.07 per day (n = 123; P = 6 × 10⁻¹⁶). Ferritin fell in both windows, only modestly more slowly in the second (−3.33 then −2.71 ng/mL per day; n = 187, all participants with three ferritin draws; P = 6 × 10⁻⁴). Within participants, the median fraction of the Day-2 to Day-22 change completed by Day 8 was 100% for TSAT and 60% for ferritin (n = 117, excluding six with no change; Wilcoxon P = 3 × 10⁻⁵; Fig. 3c,d), and the result held among participants whose indices changed appreciably (n = 68; P = 2 × 10⁻⁸; Methods). The contrast did not depend on the per-participant fraction: between Days 2 and 8 the geometric mean fell by 43% for TSAT (ratio 0.57, 95% CI 0.51–0.64) and by 18% for ferritin (0.82, 0.76–0.88), whereas between Days 8 and 22 TSAT did not fall further (1.07, 1.01–1.13) and ferritin fell by a further 30% (0.70, 0.66–0.75; paired comparison of the two indices in each interval, P = 2 × 10⁻⁸ and 2 × 10⁻¹⁸; n = 123). Because both indices came from the same blood draws, the contrast cannot reflect differences in severity, sampling time or follow-up.

**Figure 3:**
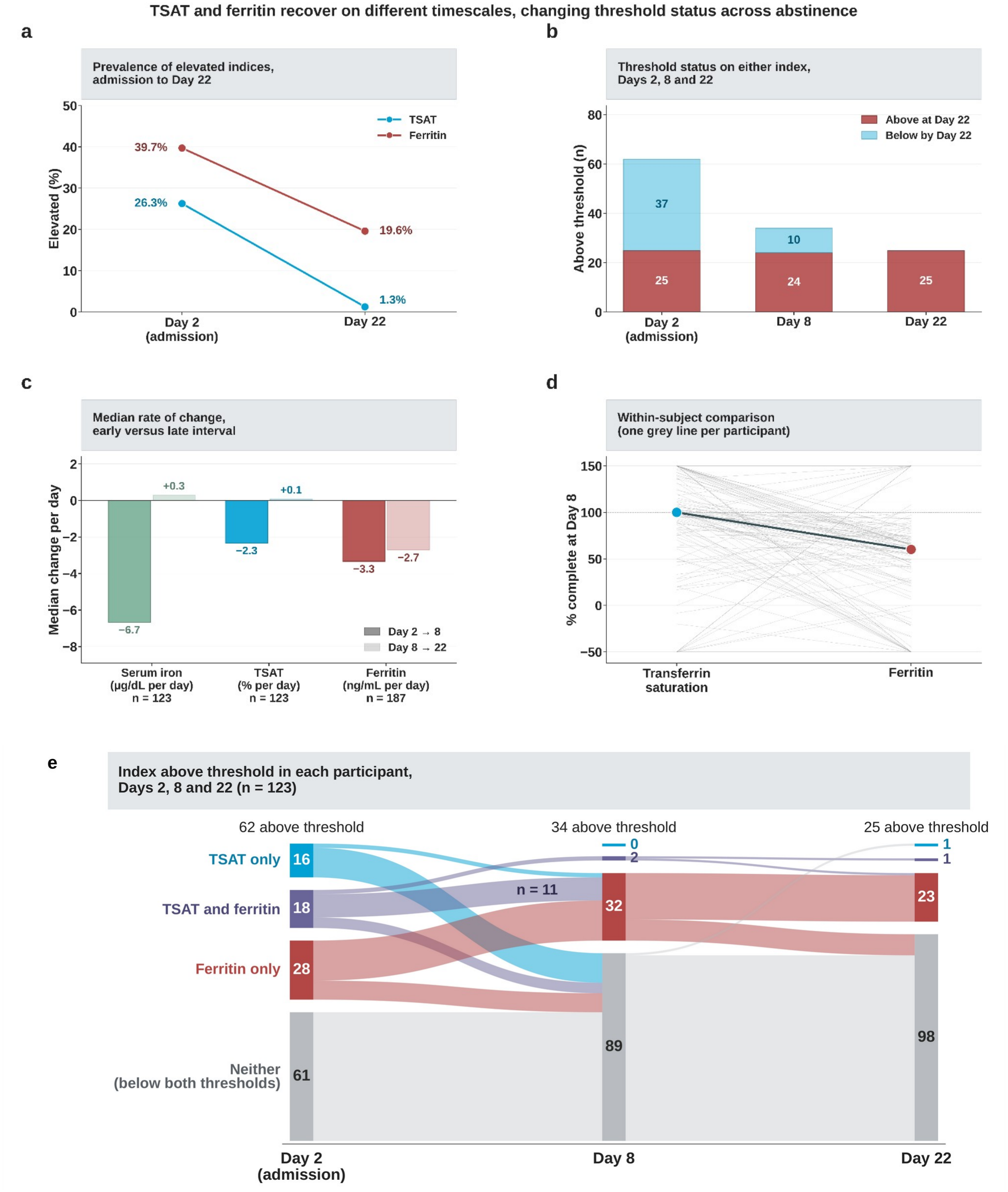
TSAT and ferritin recover on different timescales, changing threshold status across abstinence. a, Prevalence of an elevated index at admission (Day 2) and at Day 22, using sex-specific thresholds (ferritin > 300 ng/mL in men and > 200 ng/mL in women; transferrin saturation > 50% in men and > 45% in women) from the EASL clinical practice guidelines [38]. Transferrin saturation was elevated in 62 of 236 participants (26.3%) at Day 2 and 3 (1.3%) at Day 22; ferritin in 83 of 209 (39.7%) and 41 (19.6%). Of those elevated at Day 2, 60 of 62 (transferrin saturation) and 44 of 83 (ferritin) were below threshold at Day 22; the Day-22 counts include 1 and 2 participants newly above threshold. b, Number of the 123 participants with all three blood draws that were above threshold on either index at Days 2, 8 and 22, divided by status at Day 22 (dark, above threshold at Day 22; light, below threshold by Day 22). Of the 98 below threshold at Day 22, 37 had been above it at Day 2 (27 below it by Day 8 and 10 between Days 8 and 22), and none moved the other way (exact McNemar P = 1.5 × 10⁻¹¹); the number above threshold fell from 62 to 34 between Days 2 and 8 (exact McNemar P = 7.5 × 10⁻⁹). Operating characteristics against Day-22 status are given in Extended Data Table 2e; because ferritin has not reached steady state by Day 22 (Extended Data Fig. 3), Day 22 is a later reference draw rather than a diagnostic standard. c, Median per-day rate of change within each interval (Days 2–8, 6 days; Days 8–22, 14 days; n = 123 for serum iron and transferrin saturation, 187 for ferritin): serum iron −6.67 then +0.29; transferrin saturation −2.33 then +0.07; ferritin −3.33 then −2.71. Early versus late, Wilcoxon signed-rank P = 7 × 10⁻¹⁴, 6 × 10⁻¹⁶ and 6 × 10⁻⁴. With no draw between Days 2 and 8, the early rate may conceal a nadir and partial rebound. d, Fraction of the Day-2 to Day-22 change completed by Day 8 in each of 117 participants (values above 100% indicate overshoot); grey lines are individuals and the heavy line joins the medians. Transferrin saturation median 100%, ferritin 60% (Wilcoxon signed-rank P = 3 × 10⁻⁵, on unclipped values). For display, values outside −50% to 150% (43 of 117 participants) are drawn at those limits. e, Index above threshold in each of the 123 participants with three draws at Days 2, 8 and 22 (neither, TSAT only, ferritin only, or both). Bar heights and numbers give participants in each state; bands show transitions between adjacent draws and are coloured by the state of origin. Of the 18 participants above both thresholds at Day 2, 11 exceeded only the ferritin threshold at Day 8. All tests are two-sided, without correction for multiple comparisons.

Measurement error, regression to the mean, a floor effect and hemoconcentration are unlikely to fully explain this difference (Methods): the contrast appeared in group geometric means of 116 participants not selected on their admission value (Fig. 4a,b), the median Day-8 TSAT (21%) was close to its Day-22 median (22%), and transferrin did not fall (Fig. 4e).

**Figure 4:**
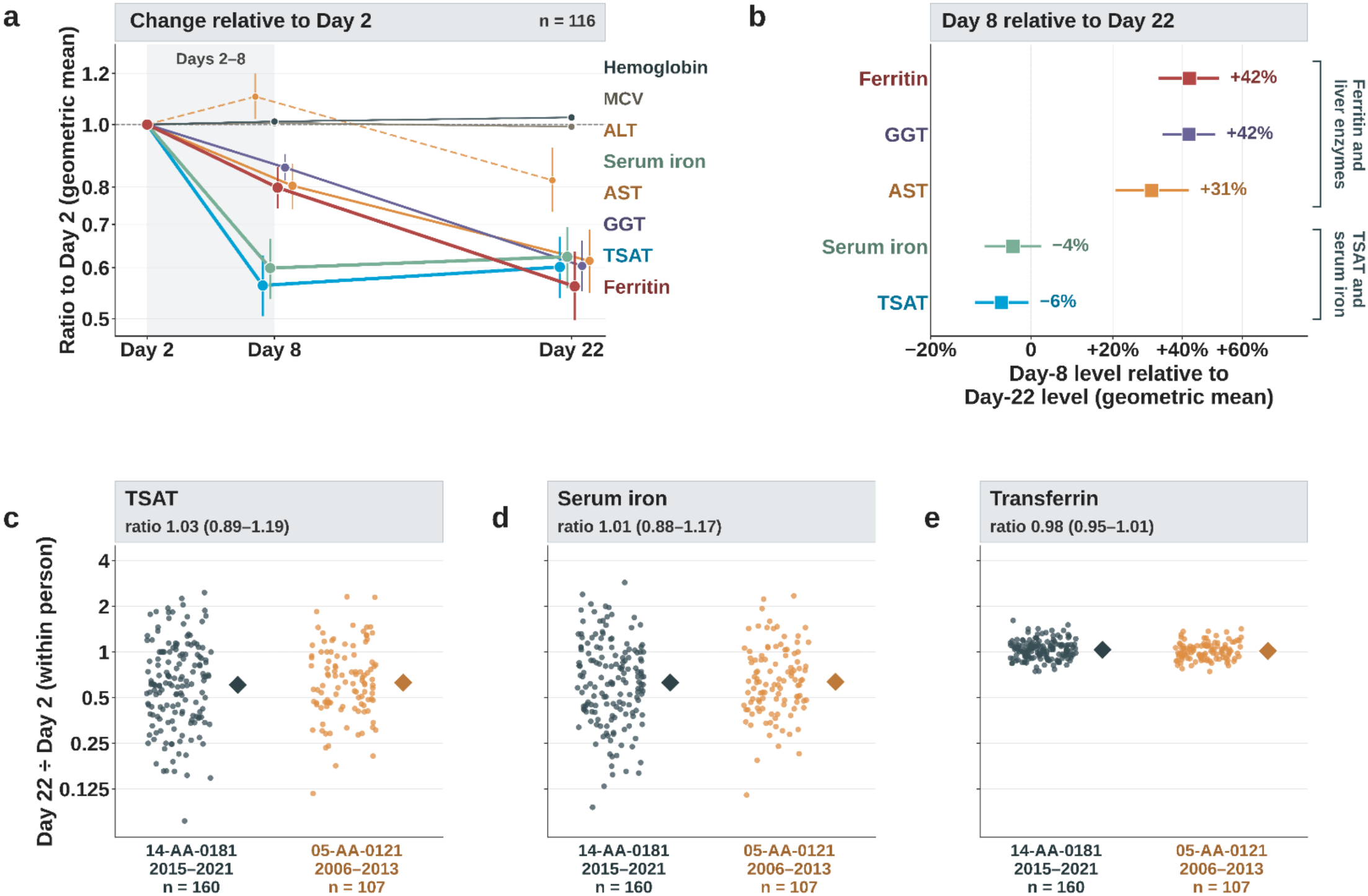
Ferritin recovers more slowly than TSAT, on a timescale closer to that of liver enzymes, and the TSAT decline is consistent across protocols. a, Geometric-mean ratio to Day 2 at Days 8 and 22 (95% bootstrap CI, 5,000 participant resamples) for eight indices in the same 116 first-admission participants with all three draws of every index (protocol 14-AA-0181). Points are offset horizontally for legibility, and the dashed line marks no change. Mean corpuscular volume (MCV) and hemoglobin, which change little within three weeks, serve as negative controls. Alanine aminotransferase (ALT) rises at Day 8 before falling. b, How far each index on Day 8 still was from its Day-22 level: the percentage by which the Day-8 geometric mean exceeded the Day-22 geometric mean (95% bootstrap CI from the same resamples as in a; log scale). Zero (dashed line) means that the index had already reached its Day-22 level by Day 8; a positive value means that it continued to fall after Day 8. Values: transferrin saturation −6% (−12 to −1%), serum iron −4% (−10 to 2%), aspartate aminotransferase (AST) +31% (21–42%), gamma-glutamyl transferase (GGT) +42% (34–51%) and ferritin +42% (33–52%). Indices are shown only if they changed by at least 10% between Day 2 and Day 22 and showed no significant opposite change at Day 8. Within participants, the Day-8 change in ferritin differed from that in transferrin saturation (P = 2 × 10⁻⁷). It was not distinguishable from that in GGT (P = 0.07; P = 0.23 in all 182 participants with both indices complete), which is not evidence of equivalence. c–e, Within-person ratio of the Day-22 to the Day-2 value of transferrin saturation (c), serum iron (d) and transferrin (e) in protocols 14-AA-0181 (2015–2021, n = 160) and 05-AA-0121 (2006–2013, n = 107), which share no participants. Each protocol contributes its first record per participant with both draws, so this is the one analysis not restricted to first admissions (Methods). Points are individuals and diamonds the geometric mean, on a log scale; the dashed line marks no change. Ratios of geometric means (05-AA-0121 over 14-AA-0181, Welch 95% CI) were 1.03 (0.89–1.19) for transferrin saturation, 1.01 (0.88–1.17) for serum iron and 0.98 (0.95–1.01) for transferrin. Two one-sided tests at ±10% established equivalence for transferrin (P = 5 × 10⁻⁶) but not for transferrin saturation (P = 0.20) or serum iron (P = 0.12). Day-8 draws exist only in 14-AA-0181. Within-participant comparisons use the Wilcoxon signed-rank test. All tests are two-sided, without correction for multiple comparisons.

Excluding the 2 of 123 three-draw participants with recorded cirrhosis left the Day-8 result unchanged (TSAT 100% against ferritin 61%; n = 115; P = 5 × 10⁻⁵). Completion of three draws depended on enrollment period, and after adjustment for enrollment year no clinical covariate was associated with completion (Extended Data Table 2a–c).

### Ferritin recovers on the timescale of liver enzymes

In the 116 participants with all three draws of every index, we compared ferritin with liver enzymes, which recover over weeks, and with mean corpuscular volume (MCV) and hemoglobin, which change little within three weeks (Fig. 4a,b). On Day 8, ferritin was still 42% above its Day-22 level (95% CI 33–52%), as were AST (31%, 21–42%) and GGT (42%, 34–51%), whereas TSAT and serum iron were already at or slightly below theirs (−6%, −12 to −1%, and −4%, −10 to 2%). Within participants, the Day-8 change in ferritin differed from that in TSAT (P = 2 × 10⁻⁷) but not detectably from that in GGT (P = 0.07); MCV and hemoglobin changed by less than 3%. The Day-2 to Day-22 fall in TSAT and serum iron was similar in two protocols that share no participants (Fig. 4c–e).

### Change in threshold status of admission iron-index elevations by Day 22

With sex-specific thresholds (ferritin > 300 ng/mL in men and > 200 ng/mL in women; TSAT > 50% in men and > 45% in women) [38], TSAT was elevated at admission in 62 of 236 participants (26.3%); 60 of these (97%) were below threshold at Day 22, and 32 of the 34 with a Day-8 draw were already below it by Day 8. Ferritin was elevated at admission in 83 of 209 (39.7%); only 44 (53%) were below threshold at Day 22, and only 22 of the 70 with a Day-8 draw by Day 8 (Fig. 3a).

Because TSAT and ferritin are often assayed together, we classified each of the 123 participants with three draws as above threshold if either index exceeded its cut-off (Fig. 3b; Extended Data Table 2d). Of the 98 below threshold at Day 22, 37 had been above it at Day 2; 27 of these were below it by Day 8 and 10 crossed between Days 8 and 22, and none moved in the opposite direction (exact McNemar P = 1.5 × 10⁻¹¹). The proportion above threshold fell from 50% at Day 2 to 28% at Day 8 (62 and 34 of 123; exact McNemar P = 7.5 × 10⁻⁹). At Day 2, 16 positives exceeded only the TSAT threshold, 28 only the ferritin threshold and 18 both; at Day 8, 32 of the 34 exceeded only the ferritin threshold. These 32 comprised 19 participants who had exceeded only the ferritin threshold at Day 2, 11 who had exceeded both thresholds and 2 who had exceeded only the TSAT threshold (Fig. 3e; Extended Data Table 2g). In the 11 who moved from both to ferritin only, TSAT fell to 10–34 points below its threshold, whereas ferritin remained at a median 1.56 times its threshold (Extended Data Fig. 2). Operating characteristics against Day-22 status, a longitudinal reference and not a diagnostic standard for iron overload, are given in Extended Data Table 2e.

Day 22 was not a steady state. Ferritin continued to decline between Days 8 and 22, and in interval-censored survival analysis of participants elevated at Day 2 the estimated median time to normalization was 18.1 days (95% CI 11.4–32.9), with an estimated 45.8% still elevated at Day 22 (Extended Data Fig. 3; Methods). The proportion of ferritin elevations that normalized by Day 22 is therefore a lower bound.

### Day-1 liver enzymes and the velocity of iron-index recovery

Recovery velocities varied widely, and some patients worsened (Supplementary Table 1); velocities differed by tercile of the Day-2 value (Fig. 5a). Patients with higher Day-1 AST appeared to recover faster in serum iron, TSAT, transferrin and ferritin (P = 0.017 to 2.5 × 10⁻³²; Fig. 5b), but AST was correlated with the Day-2 value, patients who start further from their recovered level have more room to change, and the velocity across Days 2, 8 and 22 contains the Day-2 value itself. We therefore repeated the test holding the Day-2 value constant and with velocity estimated from Days 8 to 22 only, which does not use the Day-2 draw (Methods). With the Day-2 value held constant, only weak associations remained, for transferrin and ferritin (partial r = +0.13 and −0.16; P = 0.040 and 0.019; Fig. 5c), and none survived correction across the five indices. With the Days 8–22 velocity and the Day-2 value held constant, none remained (P = 0.089 to 0.53); without that adjustment, the Days 8–22 ferritin velocity was still associated with AST (r = −0.45). Day-1 ALT gave the same picture.

**Figure 5:**
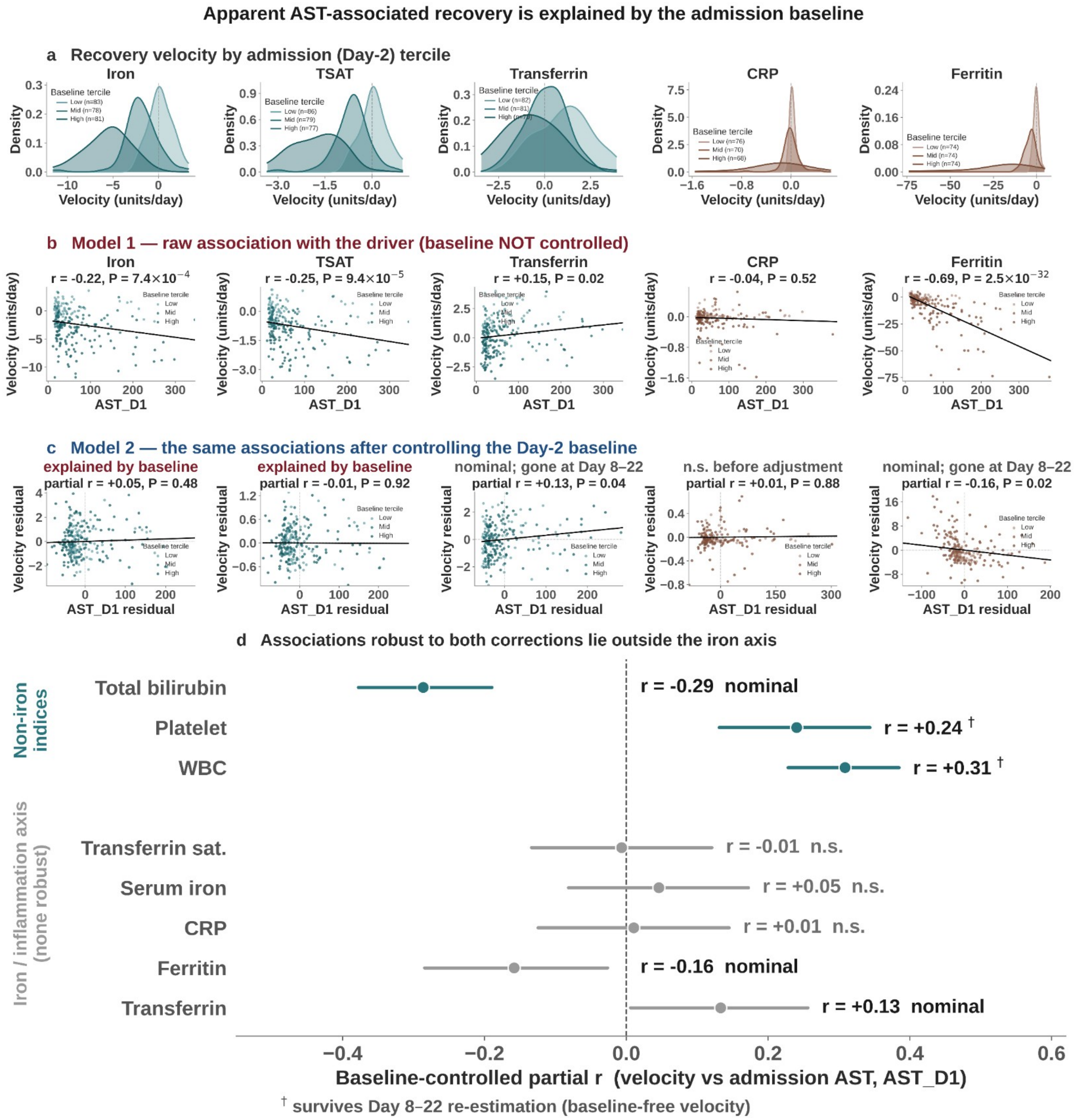
Day-1 AST and iron-axis recovery velocity before and after adjustment for the Day-2 index value. Recovery velocity is β₁ across Days 2, 8 and 22 (units per day). The driver is Day-1 aspartate aminotransferase (AST_D1), drawn on a different day from any value in the slope (Methods). Columns are serum iron, transferrin saturation, transferrin, CRP and ferritin; one observation per participant (n = 239, 239, 239, 213 and 221). a, Velocity by tercile of the Day-2 value (kernel density). Because velocity includes Day 2, this separation is partly arithmetic; the panel illustrates that dependence rather than a result. b, Model 1 (velocity on driver) against Model 2 (adding the Day-2 value). Model 1 (β, coefficient per U/L of AST_D1): serum iron β = −0.010, P = 7.4 × 10⁻⁴; transferrin saturation β = −0.003, P = 9.4 × 10⁻⁵; transferrin β = 0.004, P = 0.017; ferritin β = −0.160, P = 2.5 × 10⁻³²; CRP P = 0.52. Model 2: driver P = 0.019–0.92; baseline term P = 3.2 × 10⁻¹¹ to 5.1 × 10⁻⁸⁰, raising R² by 0.19–0.73. Panel titles in c give the classification (red, explained by the Day-2 value; grey, nominal or not significant). c, Partial correlations after removing the Day-2 value from velocity and driver by linear residualization: serum iron +0.046 (P = 0.48), transferrin saturation −0.007 (P = 0.92), transferrin +0.133 (P = 0.040), CRP +0.010 (P = 0.88), ferritin −0.158 (P = 0.019). Re-estimating these partial correlations with velocity from Days 8–22, which excludes the admission draw, leaves all five null (P = 0.089–0.53). d, Comparison indices: baseline-controlled partial correlations with AST_D1 for the five indices above (grey) and three non-iron indices (teal); bars, 95% CI (Fisher transformation); daggers, associations that persist under the Days 8–22 re-estimation. White-cell count r = +0.31 (n = 516)†, platelet count r = +0.24 (n = 304)†, total bilirubin r = −0.29 (n = 367; Days 8–22 P = 0.060). P values are two-sided and uncorrected; results for all indices and Benjamini–Hochberg q values are in Supplementary Table 1, and results for the ALT_D1 driver are in Source Data.

By contrast, in an exploratory analysis, patients with higher admission CRP showed a faster ferritin decline between Days 8 and 22 (partial r = −0.31, P = 1.2 × 10⁻⁵, n = 187), a velocity that does not use the admission draw; the association held after adjustment for admission ferritin (r = −0.28, P = 9 × 10⁻⁵) and was strongest in patients with the highest admission ferritin (Methods; Supplementary Table 2).

The corrections did not abolish every association: outside the iron axis, Day-1 AST remained associated with the recovery velocity of white-cell and platelet counts under both corrections (Fig. 5d), and 8 of 26 indices retained an association after baseline adjustment (q < 0.05; Supplementary Table 1), so the loss of the iron-index associations does not reflect an estimator too stringent to detect any association.

### Polygenic scores predict index levels but not recovery velocity

We tested a CRP PGS and scores for four iron traits (ferritin, serum iron, total iron-binding capacity and TSAT) against their corresponding measured phenotypes, using transferrin as a proxy for unmeasured total iron-binding capacity, with each threshold fixed by calibration against its own index before any velocity analysis (Fig. 6a,b; Source Data Fig. 6; Methods).

**Figure 6:**
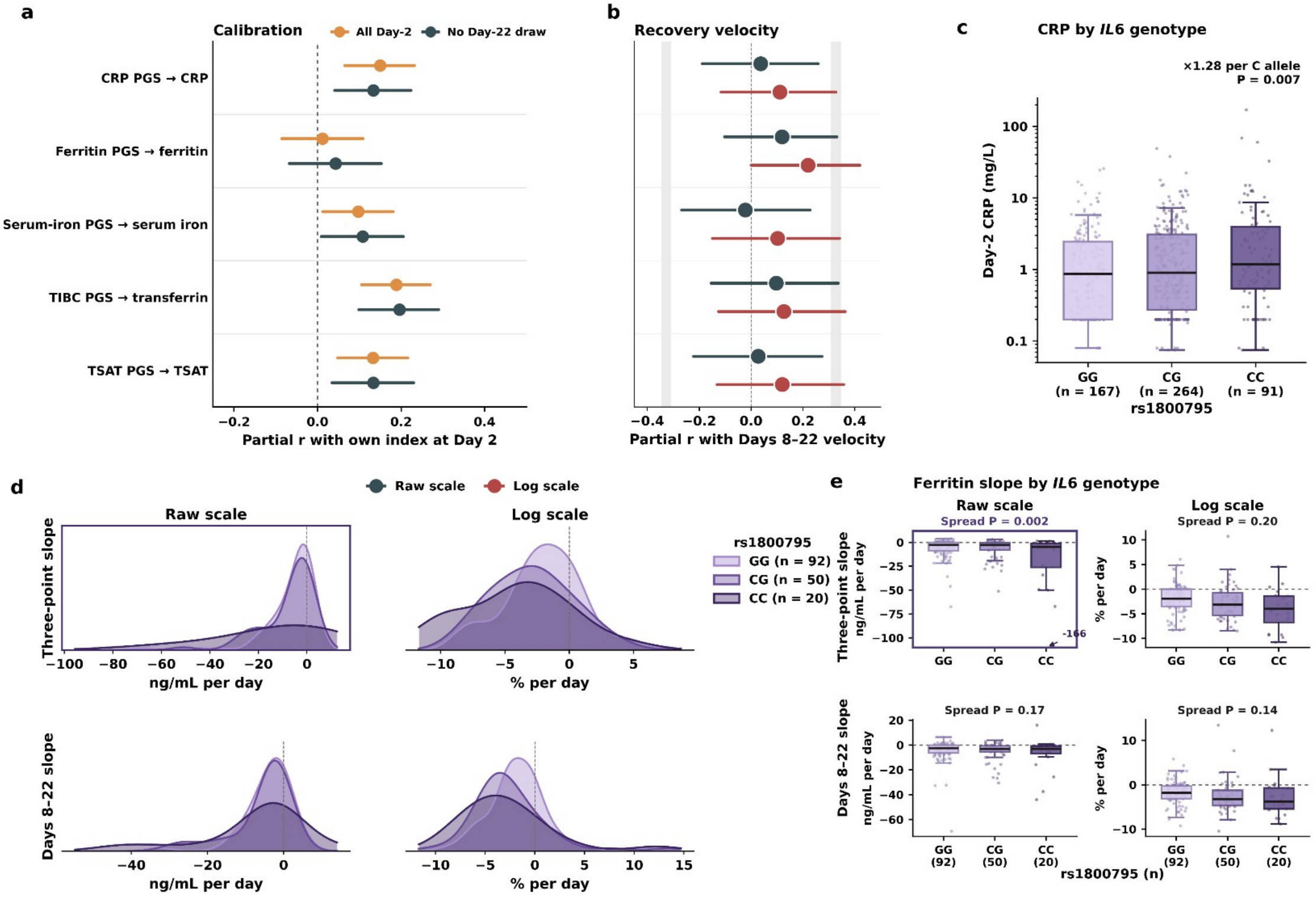
Common genetic variation is associated with iron and inflammatory index levels but not detectably with recovery rate. a,b, Polygenic scores for CRP and four iron traits (ferritin, serum iron, total iron-binding capacity and transferrin saturation) tested against their own index (transferrin for total iron-binding capacity, which was not measured) in participants of European ancestry (European-ancestry proportion ≥ 0.8), adjusted for age, sex and ancestry proportions. Iron scores are shown at the P-value threshold fixed by Day-22 calibration before any velocity test (Methods). Points, partial r; bars, approximate 95% CI. a, Partial r with the score’s own index at Day 2, in all participants with a Day-2 value (orange; n = 407–531) and in those without a Day-22 draw, who played no part in threshold selection (slate; n = 316–447). b, Partial r with the Days 8–22 velocity of the score’s own index, on raw and log scales (n = 63–80 for the iron scores and 77 for the CRP PGS); grey bands mark the smallest |r| detectable at 80% power (0.31–0.35). c, Day-2 CRP by IL6 rs1800795 genotype in the European-dominant stratum (GG 167, CG 264, CC 91; log axis); CRP was 28% higher per C allele (P = 0.007; additive model). d,e, Ferritin recovery velocity by rs1800795 genotype in 162 participants (GG 92, CG 50, CC 20), crossing estimator (three-point β₁, which contains Day 2, versus the Days 8–22 slope) with scale (raw versus log), shown as densities (d) and box plots (e). Brown–Forsythe P for dispersion is given above each panel in e; dispersion differed only for the raw three-point β₁ (boxed in e), and no per-allele effect on location was detected (ancestry-adjusted P = 0.08–0.88). Boxes, median and interquartile range; whiskers, 1.5 × interquartile range; points, individuals. One value beyond the axis range in e is shown by an arrow with its value (−166 ng/mL per day). Per-threshold results, Kruskal–Wallis tests, dispersion by polygenic score and the ancestry stratification of rs1800795 are in Source Data Fig. 6 and Supplementary Table 3. All tests are two-sided.

Prediction was modest. In participants of European ancestry (European-ancestry proportion ≥ 0.8), the partial correlation of the CRP PGS with log CRP was 0.15 at Day 2 (P = 5.9 × 10⁻⁴, n = 531) and 0.31 at Day 22 (P = 0.006, n = 85), and the iron PGS gave r = 0.29, 0.17, 0.14 and 0.12 at Day 22 for transferrin, TSAT, serum iron and ferritin (P = 3.9 × 10⁻⁴, 0.038, 0.080 and 0.13; n = 157). At Day 2, the total iron-binding-capacity, TSAT and serum-iron scores were also associated with their cognate measure (r = 0.19, 0.13 and 0.10; P = 1.4 × 10⁻⁵, 0.002 and 0.026; n = 528–529), whereas the ferritin PGS was not (r = 0.01, P = 0.81). The larger Day-22 correlations did not indicate stronger prediction after abstinence: in participants with both draws, no score predicted its index more strongly at Day 22 than at Day 2 (prespecified paired test; all q ≥ 0.62; Methods).

Because CRP is synthesized by the liver, we also tested Day-1 liver chemistry. The CRP PGS was associated with Day-1 GGT (partial r = 0.13, P = 8 × 10⁻⁵, q = 2 × 10⁻⁴, n = 999; 15% higher GGT per s.d. of score, 95% CI 8–24%), also after adjustment for drinks per day and with similar size in controls (r = 0.11, n = 267; interaction with AUD status P = 0.59); associations with AST and ALT were small (r = 0.06) and did not persist after that adjustment.

At the selected thresholds, no PGS predicted the Days 8–22 velocity of its cognate index (|r| ≤ 0.22, all P ≥ 0.06; n = 63–80 for the iron scores and 77 for the CRP PGS, with 80% power to detect |r| ≥ 0.31–0.35; Fig. 6b); among the fixed-threshold scores, one nominal association of opposite sign did not survive correction (q = 0.17; Source Data Fig. 6). The association of the ferritin PGS with log-scale ferritin velocity in the three-draw subset (r = 0.25, P = 0.019, n = 98) did not survive correction (q = 0.08; Source Data Fig. 6).

### IL6 rs1800795: CRP level and recovery dynamics

Of five candidate loci selected for evidence of functionality (IL6 rs1800795 [31], HFE C282Y rs1800562 and H63D rs1799945, PNPLA3 rs738409 and CRP rs1205; Methods), four were associated with admission level after correction across the 30 locus–index combinations (additive model, adjusted for age, sex and ancestry). Day-2 CRP rose with the number of IL6 rs1800795 C alleles, with heterozygotes intermediate (18% higher in CG and 67% higher in CC than in GG; 26% higher per C allele, 95% CI 8–46%, P = 0.003, q = 0.03, n = 1,002; 28% per allele within the European-dominant stratum, P = 0.007, n = 522; Fig. 6c). As positive controls, the CRP rs1205 minor allele was associated with lower CRP (19% lower per allele, 95% CI 8–29%, q = 0.02), HFE C282Y with lower transferrin (−14 mg/dL per allele, q = 0.02) and HFE H63D with higher TSAT (+5.0 percentage points per allele, q = 0.04), consistent with reported effects of these variants (Supplementary Table 3b).

The dispersion of ferritin recovery velocity differed by IL6 rs1800795 genotype (Brown–Forsythe P = 0.002, n = 192) and was similar after ancestry adjustment, but the association was attenuated on the log scale (P = 0.04 in all 192 participants; P = 0.20 in the 162 contributing to both estimators) and was not detectable when recovery was re-estimated from Days 8 to 22 (P = 0.17, n = 162; Fig. 6d,e). Velocity did not change with the number of C alleles under any estimator or scale (ancestry-adjusted per-allele P = 0.08–0.88; Fig. 6e). Admission ferritin and CRP were themselves more dispersed in CC than in GG participants (CC-to-GG ratio of baseline dispersion 2.80 and 2.82, against 0.79–1.27 for the other indices), which can contribute to the dispersion of a slope that includes the admission value. With the Days 8–22 estimator, no genotype association with recovery survived correction across the 30 locus–index combinations (smallest q = 0.63; Methods; Supplementary Table 3).

### Iron indices normalized despite near-universal iron supplementation

Among 1,086 AUD patients with medication records, 92% received a daily multivitamin containing 18 mg of elemental iron before Day 22 (Extended Data Fig. 4f; Supplementary Table 4), and 1% had recorded preadmission iron supplementation. Therapeutic iron beyond the multivitamin was given to 42 (4%; median first dose on Day 9), mostly oral polysaccharide–iron complex 150 mg or ferrous sulfate 325 mg; it was given at clinical discretion for marked deficiency, and these patients had lower admission ferritin than the others (median 58 versus 210 ng/mL; P = 3 × 10⁻⁶). TSAT and serum iron therefore normalized despite ongoing low-dose iron intake.

## DISCUSSION

Between-patient variation in transferrin saturation narrowed sharply during the first week of abstinence, and patients’ relative ranks were weakly preserved from admission to Day 22. Ferritin ranks were substantially more stable over the same period. Because the distribution of transferrin saturation, and with it the proportion of patients above screening thresholds, changed within days whereas that of ferritin changed slowly, studies sampling patients at different times during abstinence may reach different conclusions about iron indices in alcohol use disorder. Measurements taken at admission and approximately three weeks later therefore capture different physiological states.

Earlier serial studies are consistent with these kinetics. Serum iron returned to normal within the first week of abstinence in cohorts of 26 and 58 inpatients [25,26]. Ferritin returned to the reference range within one to two weeks, depending on liver injury, in a cohort with lower admission values [25], but remained above normal at day 11 except in patients without liver disease in a cohort with higher values [26]; in a third, TSAT and ferritin were jointly elevated in 45–60% of patients at admission, and over two weeks mean TSAT fell from 46–59% to 27–36%, whereas mean ferritin, although roughly halved, was still 340–469 ng/mL [27]. A fall in TSAT and ferritin after withdrawal was also noted in nine patients, with the suggestion that admission values can be misleading [39]. The present data quantify the difference in recovery timing within the same participants, follow the spread of each index and the stability of patients’ ranks across draws, track how individuals moved across screening thresholds, and add genome-wide genotypes that separate associations with level from associations with rate, and day-level medication records.

The rapid recovery of transport iron is compatible with a two-term account. In experimental models, alcohol suppresses hepcidin through oxidative stress and HIF-mediated C/EBPα loss [5,40], so more iron leaves macrophage stores for plasma [41], although serum hepcidin was not reduced in a large cohort of heavy drinkers [18]. Alcohol also disrupts heme synthesis in erythroblasts, potentially altering erythroid iron utilization [10,24]. Both effects could reverse during early abstinence, consistent with first-week normalization of serum iron and TSAT. Reduced absorption after cessation may also contribute, although alcohol has not consistently increased iron absorption [6–9]; because plasma iron is a small pool that turns over several times a day, these measurements cannot apportion the fall among absorption, macrophage release and erythroid uptake. An IL-6-driven route also fits poorly, because IL-6 induction of hepcidin lowers TSAT [42] and that induction has not been observed with alcohol exposure [4,43].

Ferritin follows a different logic. Intracellular ferritin synthesis is regulated in part through IRP–IRE signaling [44], whereas circulating ferritin also reflects inflammation and hepatocellular injury [12]; in an earlier serial study, admission ferritin tracked liver enzymes whereas serum iron did not, and changes in the two during abstinence were uncorrelated [25]. Ferritin’s trajectory resembled those of GGT and AST more than that of TSAT, and in an exploratory analysis that did not use the admission draw, ferritin fell faster when admission CRP was higher. These observations are compatible with hepatic and acute-phase components of ferritin elevation, but we did not measure hepcidin, IL-6 or soluble IL-6 receptor and cannot distinguish them.

Beyond the group differences, most AUD patients overlapped controls on every iron index, and a minority sat at the extremes [15,18,45]; it is this minority, not the shift in means, that a screening threshold flags. Day-1 AST predicted the recovery velocity of iron indices, but the associations did not persist once the Day-2 value was held constant. Two processes can produce such associations without an effect on rate: mathematical coupling [46,47], because with draws on Days 2, 8 and 22 the admission value carries about 38% of the weight of the fitted slope, and level dependence, because patients who start higher have more room to fall; for ferritin the second predominated, as the association persisted in the Days 8–22 slope until the Day-2 value was held constant. The attenuation after adjustment for the Day-2 value, together with the absence of adjusted associations using Days 8–22 velocity, is consistent with baseline dependence and mathematical coupling, although an effect confined to the first week of abstinence cannot be excluded.

The genetic analyses showed the same pattern. IL6 rs1800795 genotype was associated with the spread of ferritin recovery only on the raw scale and only when the slope included the admission value, and CC participants also had more dispersed admission ferritin and CRP, which can carry into such a slope. Coupling is easily overlooked in studies of change from baseline, and estimators that exclude the admission value are a simple safeguard. By contrast, polygenic scores and candidate variants predicted their cognate measures at admission, and prediction did not strengthen after abstinence in participants with both draws, so constitutional influences on these indices were measurable without waiting for a recovered state, although a modest increase could not be excluded; no PGS or candidate variant was associated with Days 8–22 recovery after correction, within the power limits set out below.

A single draw early in abstinence need not reflect values after sustained abstinence. Because TSAT and ferritin recover at different rates, the index behind a positive combined screen changes over time: either index at admission, but almost only ferritin by Day 8.

Several features of the design limit inference. Trajectories were unavailable in controls, who were sampled once, as outpatients, so the reference distribution is not matched for setting or for time since the last drink. Participants with serial draws were more severely affected than the cohort as a whole (Extended Data Table 1), and few had severe liver disease, so the trajectory results apply to moderate and severe AUD during inpatient withdrawal without advanced liver disease. Day-1 liver enzymes are themselves products of the illness, so their associations with recovery do not establish direction.

The longitudinal genetic analyses were less powered than the level analyses: only 20 CC participants contributed to the Days 8–22 genotype analysis, and the polygenic velocity analyses could not exclude rate effects as large as the level effects detected. The iron PGS tracked continental ancestry more strongly than the CRP PGS (r with European proportion 0.50–0.92 against 0.16), so genetic analyses require ancestry adjustment, and the IL6 rs1800795 C allele is rare in African-ancestry participants (frequency 0.05 here), so this association rests largely on European-ancestry carriers. Sex-stratified analyses were underpowered, and menstrual and menopausal status were not recorded, a material gap for iron phenotypes in premenopausal women. All 123 participants with complete three-point data received an iron-containing multivitamin (median, 21 of 21 days), leaving no unsupplemented comparison group for the longitudinal trajectories.

In conclusion, elevated TSAT during acute withdrawal is largely time-dependent: almost all admission elevations resolved within three weeks, most of them within the first. Ferritin elevation, by contrast, persisted at three weeks in about half of cases, so it more often reflects a slower process, which may include true iron loading. Detecting smaller genetic effects on recovery rate will require larger cohorts with serial draws during abstinence, estimators that exclude the admission value, and ancestry adjustment.

## METHODS

### Participants and ethics

This study is a secondary analysis of coded data from participants evaluated at the NIAAA intramural clinical research program at the NIH Clinical Center between 2005 and 2023, under NIAAA protocols 98-AA-0009 (non-treatment-seeking participants with AUD and controls), 05-AA-0121 (treatment-seeking inpatients) and 14-AA-0181 (a natural history protocol that enrolls treatment-seeking inpatients, non-treatment-seeking participants and controls). All three protocols enrolled adults (18–91 years at first admission in this dataset). Protocol 98-AA-0009 enrolled people in good health who were not seeking treatment for alcohol or other drug use and excluded serious medical conditions that required ongoing treatment. Protocol 05-AA-0121 enrolled people seeking help for alcohol-related problems and excluded those with medical problems that could not be managed at the NIH Clinical Center, with neuropsychiatric conditions that precluded informed consent, with court-mandated or involuntary treatment, or who were likely to be incarcerated during the protocol. Protocol 14-AA-0181 assigns participants by self-report to a treatment-seeking or a non-treatment-seeking group and excludes prisoners, pregnant candidates and candidates with a severe medical or mental health disorder that would impair participation. The protocols are registered at ClinicalTrials.gov (NCT00001673, NCT00106093 and NCT02231840, respectively). Treatment-seeking participants were admitted for inpatient treatment, and non-treatment-seeking participants and controls attended as outpatients. Diagnoses were made with the Structured Clinical Interview for DSM-IV (SCID-IV; 2005–2017, n = 1,331) or for DSM-5 (SCID-5; 2017–2023, n = 1,028); 60 participants had no interview record. Lifetime alcohol use disorder denotes DSM-IV alcohol abuse or dependence, or DSM-5 alcohol use disorder, at any time. Laboratory values were routine clinical results obtained under these protocols and were retrieved from the NIH Biomedical Translational Research Information System; interview and questionnaire data came from the NIAAA clinical database. Each protocol was approved by the NIH Institutional Review Board, and all participants provided written informed consent. The present secondary analysis of coded data was conducted under protocol IRB002000, approved by the NIH Institutional Review Board.

### Timepoints and terms

Four protocol-fixed draw days are used. Day 1 is the admission-day draw (an outpatient visit in the non-treatment-seeking arm), taken before any study medication, at which routine chemistry, complete blood count and liver enzymes were obtained in both study arms; it supplies the driver variables. Day 2 is the first inpatient draw and the first iron panel in the treatment-seeking arm; ‘admission’ and ‘baseline’ always mean Day 2, and a Day-1 value is always named as such. Days 8 and 22 are the second and third inpatient draws. Recovery velocity is estimated across Days 2, 8 and 22 unless the Days 8–22 window, which excludes the admission draw, is stated. Because draw days are fixed by protocol, the interval between the last drink and Day 2 varies between participants; it was not recorded precisely enough to model and is a source of unmodeled variation in admission level.

### Study arms and the timing of iron measurements

Iron indices were drawn fasting in both arms, which places them on different study days. Non-treatment-seeking participants attend a fasting outpatient visit, so their iron panel was drawn on Day 1 (1,443 admission records with ferritin); treatment-seeking participants are rarely fasting on admission, so theirs was drawn on Day 2 (989 records). No admission record contributed to both, although 13 participants had a Day-1 panel in one admission and a Day-2 panel in another. Controls exist only in the non-treatment-seeking arm, so comparisons with controls use Day-1 values, and longitudinal analyses use the treatment-seeking arm; all trajectories are within AUD. Day-2 transferrin saturation and serum iron were measured from 2005 and Day-2 ferritin routinely from 2009; participants without a Day-2 panel contribute to cross-sectional analyses only.

### Velocity estimation

For each participant and each index, we defined recovery velocity (β₁) as the slope from an ordinary least squares regression of the measured index values on study day (Days 2, 8 and 22). Every trajectory and its Day-1 driver come from the same admission record. The driver is taken from Day 1 so that no single measurement enters both the driver and the slope; a Day-2 driver would share a measurement with the slope and introduce direct mathematical coupling. Because iron and specific inflammatory assays were rarely ordered on Day 1, a same-index Day-1 driver was available for none of the ferritin, CRP or ESR trajectories and for 0.3% of serum-iron, TSAT and transferrin trajectories, against 100% for AST and ALT, 99.8% for total bilirubin and 99.1% for white-cell count; the driver is therefore a liver-chemistry or blood-count index. AST was the primary driver because it is abnormal in more of the analysis set (47% versus 41% above 40 U/L; medians 39 and 34 U/L), consistent with AST-predominant alcohol-related injury, although an AST:ALT ratio above two is uncommon here (8%). AST and ALT are correlated (Spearman ρ = 0.86 at Day 1), and the iron-axis pattern is similar under an ALT driver, with one exception: with the Day-2 value held constant, serum iron velocity was associated with Day-1 ALT in the opposite direction (partial r = +0.18, P = 0.007), an association absent without adjustment (P = 0.19) and with the Days 8–22 velocity (P = 0.63; Source Data); because the surviving positive controls do depend on the driver, that set is reported as driver-conditional.

β₁ averages over two unequal intervals. For serum iron and TSAT, which change mainly between Days 2 and 8, the three-point slope (−1.43 and −0.52 units/day) understates the early rate several-fold and has the wrong sign for the late one. Ferritin is closer to constant-rate (−3.33 then −2.71/day; slope −2.86), so a single slope is defensible for ferritin but not for serum iron and TSAT. β₁ is therefore a summary of total normalization per day over Days 2 to 22; the timescale comparison uses interval-specific per-day rates. A slope was fitted when the Day-2 value and at least one later value of the index were available.

Because recovery is roughly proportional, the dispersion of a raw-scale slope scales with its starting level, so a raw-scale dispersion test is partly a test of baseline level. Every velocity was therefore computed on the raw scale (units per day) and on the natural-log scale (log units per day, proportional to fractional change per day). A dispersion result on one scale only was prespecified as not reportable. Raw-scale estimates are primary for analyses tied to clinical thresholds; log-scale estimates are primary for dispersion comparisons and wherever indices are compared on a common axis. Values imputed at half the detection limit, which would form a spurious mode on the log scale, and indices with a narrow physiological range were not log-transformed.

### Mathematical coupling and baseline adjustment

A slope across Days 2, 8 and 22 contains the Day-2 value with a weight of about 38% given the unequal spacing, so a group more dispersed at Day 2 is more dispersed in slope for arithmetic reasons [46,47]. Two mechanisms need different remedies. Regression to the mean is a property of the data: an extreme admission value is partly transient state and partly measurement error, and partial regression, which removes the baseline from both velocity and driver, addresses it. Mathematical coupling is a property of the estimator: the baseline is a term in the slope, so baseline and change are negatively correlated by construction even with perfect measurement. Adjusting for baseline does not remove it, because the baseline remains inside the outcome; only an estimator that excludes the baseline does. For clinical drivers, an association was regarded as robust only if the partial association persisted when velocity was re-estimated from Days 8–22; associations that survived partial regression alone are reported with that qualification.

For exposures that precede baseline, particularly genotype, the admission value is a possible mediator, and adjusting for it is over-adjustment. For these, coupling was removed by changing the outcome (the Days 8–22 slope) rather than the model. For exposures contemporaneous with baseline (Day-1 enzymes), partial regression is appropriate and the Days 8–22 estimator is a sensitivity test.

### Exploratory analysis: admission CRP and ferritin resolution velocity

Log Day-2 CRP was tested against the Days 8–22 velocity of each of the five indices, adjusted for age and sex. Ferritin velocity was associated with admission CRP (partial r = −0.31, P = 1.2 × 10⁻⁵, n = 187; Benjamini–Hochberg [48] q = 5.9 × 10⁻⁵ across the five indices); the other four were not (CRP −0.08, TSAT −0.05, serum iron −0.05, transferrin +0.05; all P ≥ 0.30). The association was confined to the top quartile of admission ferritin (> 421 ng/mL; partial r = −0.58, P = 2.5 × 10⁻⁵, n = 45; lower three quartiles r = −0.05, −0.25 and −0.09, all P ≥ 0.10; interaction F = 49.0, P = 4.9 × 10⁻¹¹), with the same pattern by tertile (top tertile r = −0.45, P = 2.2 × 10⁻⁴; interaction P = 8.6 × 10⁻⁷). No other index interacted with admission ferritin (P = 0.35 to 0.87). The ferritin association persisted after adjustment for log admission ferritin (partial r = −0.28, P = 9 × 10⁻⁵) or log Day-8 ferritin (r = −0.27, P = 2.5 × 10⁻⁴), so it does not reflect a larger absolute fall from a higher starting level, and was weaker on the log scale (r = −0.19, P = 0.009; r = −0.15, P = 0.046 with admission ferritin). Because this analysis was exploratory and the association is concentrated in a quarter of participants, it is reported in Results as exploratory and is not used for causal inference; full results are in Supplementary Table 2. The three-point estimator gave a weaker ferritin association (r = −0.20) and a stronger CRP association (−0.26 against −0.08), the coupling artifact appearing where predictor and outcome share a draw.

### Timescale comparison and threshold status

In participants with Day-2, Day-8 and Day-22 values, change was converted to a per-day rate within each interval (6 and 14 days) before comparison, because raw change over the longer interval is otherwise inflated more than twofold. Early and late rates were compared within participants, and the fraction of the total Day-2 to Day-22 change completed by Day 8 was compared between indices by paired test; participants with no total change, for whom the fraction is undefined, were excluded (n = 117 of 123). Interval rates used every participant with all three draws of that index (serum iron and TSAT 123, ferritin 187). The paired test uses unclipped fractions; in Fig. 3d, values outside −50% to 150% (43 of 117) are drawn at those limits for display only. Restricting the paired comparison to participants whose index changed appreciably (at least 5 percentage points for TSAT and 30 ng/mL for ferritin) gave the same medians (100% and 60%; n = 68, P = 2 × 10⁻⁸).

Threshold status used sex-specific thresholds [38] at Days 2, 8 and 22 in the same participants, with Wilson confidence intervals [49]. A participant was above threshold when TSAT or ferritin exceeded its threshold. Status at Days 2 and 8 was compared with status at Day 22 under the same rule; operating characteristics relative to Day-22 status are reported in Extended Data Table 2e as an operational comparison between sampling days, not as diagnostic accuracy, because Day 22 precedes steady state. The prevalence sets (TSAT 236, ferritin 209) and the three-draw set (123) use each participant’s first admission. Interval changes were also summarized as geometric mean ratios (Day 8 to Day 2 and Day 22 to Day 8) with 95% confidence intervals from the t distribution of log ratios, and the two indices were compared within participants by a paired t-test on the difference in log ratios. Threshold-state transitions were tabulated without testing. As a sensitivity analysis, threshold status was recomputed with a TSAT threshold of 45% in both sexes and with all thresholds lowered or raised by 10%; under the primary and the three alternative definitions, 89–97% of participants above threshold at Day 8 exceeded only the ferritin threshold (Supplementary Table 5).

Completion of all three draws was modeled by logistic regression on enrollment year, age, sex, Day-1 AST and ALT, drinks per day and lifetime ethanol intake among treatment-seeking participants enrolled in 2018–2021. Stabilized inverse-probability weights from this model (range 0.65–3.5) were applied to the operating characteristics, paired changes in threshold status were tested by exact McNemar test, and specificity was compared within strata of sex, age, admission AST and drinks per day (Extended Data Table 2b–f).

Four artifacts were considered as explanations of the difference in timing between TSAT and ferritin. Measurement error would have to be large and time-varying in specimens shared by both indices. Regression to the mean arises when analyses condition on a noisy first value, yet the contrast appeared in group geometric means of 116 participants not selected or stratified on their admission value (Fig. 4a,b). A floor effect would flatten TSAT only near the bottom of its scale, yet the median Day-8 TSAT (21%, interquartile range 16–25%) was close to its Day-22 median (22%). Hemoconcentration would lower every concentration together on rehydration, yet transferrin did not fall (Fig. 4e).

### Between-patient spread across draws

In the three-draw set, each index was summarized on Days 2, 8 and 22 by its median, its interquartile range and the proportion of participants above the 95th percentile of the control Day-1 distribution (Wilson 95% CI). Proportions were compared between days by exact McNemar test; interquartile-range ratios and Spearman correlations between days are given with percentile bootstrap 95% CIs (5,000 participant resamples). CRP values below the detection limit were treated as missing (n = 117). A sensitivity analysis used all treatment-seeking participants with three ferritin draws (n = 187; 40%, 31% and 23% above the control 95th percentile; ρ = 0.80). Tests are two-sided and uncorrected for multiple comparisons.

### Time to normalization

Because ferritin is still falling at Day 22, time to normalization was estimated in the same first-admission sets as the prevalence analysis (ferritin n = 83 and TSAT n = 62 elevated at Day 2), without assuming a trajectory shape.

A first-order decay model of each participant’s steady state was also fitted, with acceptance criteria written to file before any fit. It did not meet them: for TSAT, sampling convergence and calibration to the observed Day-8 median failed, and for ferritin the participant-level steady state was not identified because it depended on whether the Day-2 value was treated as error-free or estimated. As pre-specified, the model is not reported; its specification, criteria and both runs are provided in Source Data.

Among participants elevated at Day 2, normalization time was treated as interval-censored between consecutive draws — (Day 2, Day 8], (Day 8, Day 22], or (Day 2, Day 22] without a Day-8 draw — or right-censored at Day 22 if still elevated. Weibull and log-logistic distributions were fitted by maximum likelihood (bounded intervals contributing S(L) − S(R) and right-censored observations S(L)), with confidence intervals from 400 participant-level bootstrap resamples, and a median was reported only when the two families agreed. A median falling inside the first six-day interval is an extrapolation of the assumed shape, so for TSAT the observed bound is reported instead.

### Reference-index calibration and protocol consistency

Recovery of ferritin, TSAT and serum iron was compared with that of the liver enzymes GGT, AST and ALT, which fall after abstinence, and of MCV and hemoglobin, which change little within three weeks, in the first-admission participants with positive Day-2, Day-8 and Day-22 values for all eight indices (n = 116, all from protocol 14-AA-0181). For each index the geometric-mean ratio to Day 2 at Days 8 and 22 was estimated with 95% confidence intervals from 5,000 participant-level bootstrap resamples. Whether an index had reached its Day-22 level by Day 8 was summarized as the percentage by which the Day-8 geometric mean (GM) exceeded the Day-22 geometric mean, 100 × (GM₈/GM₂₂ − 1), with a bootstrap interval from the same resamples; zero indicates no further change after Day 8. This quantity is reported only for indices with a Day-2 to Day-22 change of at least 10% and no significant change of opposite sign at Day 8 (ALT rose at Day 8 and is not reported). It is used in place of the percentage of the Day-2 to Day-22 change reached by Day 8 computed from group means, which exceeds 100% once an index has plateaued and is hard to interpret; the per-participant fraction is used only for the paired TSAT–ferritin comparison (Fig. 3d). Within-participant log changes were compared between indices by Wilcoxon signed-rank test; comparing ferritin with GGT in all 182 participants with both complete gave the same result (P = 0.23 at Day 8 and 0.67 at Day 22). Hemoconcentration at admission would lower every index as patients rehydrate, yet transferrin rose by Day 8 in the same patients (geometric-mean ratio 1.06; P = 1 × 10⁻⁶), so the fall in TSAT and serum iron is not explained by dilution. Protocol consistency used, within each protocol, the first record per participant with Day-2 and Day-22 values (TSAT and serum iron: 14-AA-0181, n = 160; 05-AA-0121, n = 107; no shared participants); this is the one analysis not restricted to first admissions, and 31 of these 267 records are a participant’s later admission. Participants from 05-AA-0121 contribute to the Day-2 and Day-22 threshold-status set but have no Day-8 draw, so the timescale and calibration analyses rest on 14-AA-0181 alone. Ratios of geometric means between protocols were estimated with Welch intervals; two one-sided tests with a ±10% margin, chosen for this check, established equivalence for transferrin (P = 5 × 10⁻⁶) but not for TSAT (P = 0.20) or serum iron (P = 0.12), so the TSAT and serum-iron declines in the two protocols are described as not differing rather than as equivalent. Within 05-AA-0121, participants with and without a Day-22 draw did not differ in Day-2 TSAT, serum iron, age, sex or drinking (P = 0.19–0.91); the two protocol sets differed in age (median 43 versus 47 years, P = 0.002) but not in Day-2 iron indices, sex or drinking.

Analyses used Python; the interval-censored likelihood was implemented directly with NumPy and SciPy, and the decay model reported in Source Data used PyMC 4.1.3. Large language models (ChatGPT, OpenAI; Claude, Anthropic) were used to assist with code development, language editing and figure formatting; the authors checked all code, analyses and text and take full responsibility for the content.

### Cohort size and the single-admission rule

The clinical file contains 2,690 admission records from 2,419 participants (Extended Data Fig. 1); 226 were admitted more than once between 2005 and 2023 (190 twice, 30 three times, 4 four times, and one each five and six times). Every analysis uses one admission per participant, the first (lowest record number). If that admission lacks the draws an analysis requires, the participant is excluded from that analysis rather than represented by a later admission. The one exception is the between-protocol comparison (Fig. 4c–e), described above. An earlier analysis version permitted index-specific record selection across admissions; all analyses reported here were rerun under the single-admission rule. Missing values were not imputed: each analysis used the participants with complete data for the variables it required, and the number analyzed is given with each result. Values below the CRP detection limit were handled as stated for each analysis.

### Candidate loci

Five variants selected for evidence of functionality or established associations with the indices studied were analyzed: IL6 rs1800795 [31], whose transcriptional effect in reporter assays depends on neighboring promoter polymorphisms [50]; HFE C282Y (rs1800562) and H63D (rs1799945) [13,32]; PNPLA3 rs738409 [51]; and CRP rs1205 [52]. Genotypes were obtained with Illumina Infinium OmniExpressExome arrays for most participants and OmniExpress arrays for the remainder. Before the two datasets were merged, samples with more than 10% missing genotypes and variants with more than 10% missing calls were removed; variants present on only one array were retained, and variants with a minor-allele frequency below 1% were removed after merging. No Hardy–Weinberg equilibrium filter was applied, because the cohort is ancestrally mixed and pooling populations that differ in allele frequency produces departures from equilibrium without genotyping error [53]. Across the 655,335 variants genotyped in at least 98% of samples, no sample had more than 10% missing genotypes and 97% of samples had no more than 1%. rs1205 and rs1799945 were genotyped directly on both arrays, each with a call rate of at least 99.9%. rs1800562 and rs738409 are present only on the OmniExpressExome array; they were genotyped directly in the samples typed on that array (71% of genotyped samples; call rate at least 99.9%) and imputed in those typed on the OmniExpress array (29%; INFO = 1.00 for both). rs1800795 was imputed (INFO = 0.994). Imputation followed phasing with SHAPEIT2 (version 2.r904) [54] and used IMPUTE2 [55] with the 1000 Genomes Project Phase 3 reference panel [56]. Genotypes were coded as the number of minor alleles (C, A, G, G and T, respectively). Admission (Day 2) level was regressed on the number of minor alleles (0, 1 or 2; additive model), adjusted for age, sex and the five non-European ancestry proportions, with heteroscedasticity-consistent (HC3) standard errors, CRP and ferritin on the log scale, and Benjamini–Hochberg correction across the 30 combinations of five loci and six indices; heterozygote and homozygote contrasts are reported in Supplementary Table 3. Recovery was tested with the Days 8–22 slope regressed on minor-allele count, adjusted for age, sex and ancestry proportions, with correction across the 30 combinations of five loci and six indices (ferritin, CRP, serum iron, TSAT, transferrin and mean platelet volume, which changes little during abstinence (median change about 1% between Days 2 and 22) and was included as a comparison index). For rs1800795 and ferritin, dispersion of recovery velocity across genotypes was tested with the Brown–Forsythe test [57] and location with the Kruskal–Wallis test, for both estimators and both scales (Fig. 6d,e).

### Polygenic score analysis

A CRP polygenic score was computed as a weighted sum of the sentinel variants of a genome-wide association meta-analysis of 575,531 individuals of European ancestry [58], using the 213 of 266 variants available in this cohort, with a companion score excluding the IL6 and IL6R regions (211 variants) as a sensitivity check (the two correlate at r = 0.95 and are not independent tests). Scores were standardized within each analysis set. Of 2,912 genotyped rows, 607 carried no clinical identifier; 2,305 participants had both a score and clinical data. Iron polygenic scores for four traits (ferritin, serum iron, total iron-binding capacity and TSAT) were computed from the summary statistics of a genome-wide association meta-analysis of up to 246,139 individuals from Iceland, the UK and Denmark [59], at nine P-value thresholds each (5 × 10⁻⁸ to 1); total iron-binding capacity was not measured in this cohort, so its score was tested against transferrin.

Velocity was the Days 8–22 slope, which does not contain the Day-2 value; the three-point slope is reported as a secondary estimator. Velocity was not adjusted for the Day-2 value, which is a possible mediator of a genetic effect. Associations were partial correlations adjusted for age, sex and the ancestry proportions for Africa, Asia, Far East Asia, Oceania and the Americas, with Europe as reference. The primary analysis was restricted to European-ancestry proportion ≥ 0.8, because a score derived from European genome-wide association studies is miscalibrated in other ancestries through differences in linkage disequilibrium and allele frequency, and covariate adjustment does not correct that; the unstratified analysis is a sensitivity check.

To avoid selecting on the outcome among 36 correlated scores (within-trait correlations −0.69 to 1.00), one threshold per trait was fixed before any velocity analysis, by the largest |r| with the trait’s own index at Day 22 in the European-dominant stratum, Day 22 being closest to the steady-state phenotype measured by the source studies. The velocity null therefore cannot be produced by the selection step. Because selection used Day 22, the Day-2 association was also estimated in participants without a Day-22 draw, who played no part in selection (Fig. 6a). The full nine-by-two calibration grid is reported, and the P ≤ 0.05 score is carried through every analysis as a fixed-threshold sensitivity check. Whether a score predicted its index more strongly at Day 22 than at Day 2 was tested in participants with both draws, under an analysis plan fixed before the test, by Steiger’s test for dependent overlapping correlations [60] with Zou confidence intervals [61] and a paired participant bootstrap, using the CRP PGS and the P ≤ 0.05 iron scores, which were not selected at Day 22, with Benjamini–Hochberg correction across the five.

Benjamini–Hochberg correction was applied within each score × estimator family, with the prespecified calibration test corrected separately from the exploratory family. Velocity dispersion by score was also tested by Breusch–Pagan regression (Source Data Fig. 6). CRP values below the assay limit (213 of 1,024 at Day 2) were set to half the limit, which makes the calibration result conservative. An alcohol-associated cirrhosis risk score (21 variants after linkage-disequilibrium pruning, weighted from a study [51] that included participants from this cohort as additional controls, so the score may not be fully independent of it) was also tested; its associations with admission transaminases and its null association with velocity were both reproduced by PNPLA3 rs738409 alone, so it is not presented as a separate genome-wide test. The CRP PGS was also tested against Day-1 liver chemistry in the first admission of each participant, with log AST, ALT and GGT as a pre-specified primary family (Benjamini–Hochberg across the three) and total bilirubin, platelet count and the AST:ALT ratio as secondary outcomes, using the same covariates and European-dominant stratum as the calibration analysis. Sensitivity analyses added drinks per day, used the score excluding the IL6 and IL6R loci, extended to all ancestries, and tested a score × AUD interaction.

### Distributional comparison with controls

Participants with and without lifetime AUD were compared on Day-1 values, using each participant’s first admission. Equivalence of means was assessed by two one-sided Welch t-tests [33] with a margin of ±0.2 pooled standard deviations, and effect sizes are given as Cohen’s d with the pooled standard deviation. Differences across the whole distribution were tested with the k-sample Anderson–Darling statistic [34], with P from label permutation. Differences at the 50th, 90th and 95th percentiles [35], interquartile-range ratios and variance ratios are reported with percentile 95% confidence intervals from 3,000 bootstrap resamples drawn within each group. For Supplementary Fig. 1, each AUD value at Days 2 and 22 was expressed as its percentile in the sex-specific distribution of Day-1 values in lifetime-AUD-free controls, with controls reweighted to the age and race composition of the AUD group within each sex (mid-rank weighted empirical distribution function); confidence intervals are from 1,000 bootstrap resamples of controls and AUD participants.

### Grouping definition for the multivariate analysis

Lifetime AUD is the grouping variable throughout. Using current AUD instead gives a larger centroid effect and a weaker dispersion effect (R² 0.008 against 0.0045; PERMDISP P = 0.07 against < 0.001; distance ratio 1.10 against 1.16), the pattern expected from a difference in spread rather than location; both are reported because the choice changes which test is significant. Race is retained at all seven recorded levels; two levels with fewer than six participants are not interpreted.

### Medication records

Coded inpatient administration records (188,607 ‘Performed’ rows with day-level timing, dose, route and frequency, covering 1,086 participants) and free-text pre-admission medication lists (2,419 participants) were matched to the clinical cohort by subject identifier. The multivitamin is part of the standard admission order set and was first given after the Day-1 draw, on Day 1 (769 of 994 recipients) or Day 2 (198), so the Day-2 panel followed at most one dose. Exposures were defined by regular-expression matching on medication name, ingredient and category and counted within Day 22. The iron content of the standard multivitamin was confirmed by a separate iron-free formulation in the same record (222 against 31,767 administrations); prior iron use appeared in about 1% of pre-admission lists, which under-record exposure. Blood transfusion, given in a few participants with severe anemia, is not captured in the medication records, so transfused participants could not be identified. For each marker–exposure pair, velocity was regressed on exposure with the marker’s Day-2 value as a covariate — appropriate here because exposure is assigned after, and partly on the basis of, the admission draw (Extended Data Fig. 4b) — and P values were corrected by Benjamini–Hochberg across the 16 tests.

### Ancestry

Multivariate analyses of the marker state (principal coordinates analysis, PERMANOVA, PERMDISP) use self-reported race, the variable available in clinical practice. Genotype and polygenic analyses use genetic ancestry estimated from ancestry-informative markers, which governs allele frequency and linkage disequilibrium and defines the European-dominant stratum. The two are not interchangeable.

### Reporting summary

Further information on research design is available in the Nature Portfolio Reporting Summary linked to this article.

## DATA AVAILABILITY

This study is a secondary analysis of coded clinical, laboratory and genotype data collected under NIAAA intramural protocols. These data are not publicly available because public release was not included in the original participant consent; they are available from the corresponding authors on reasonable request, subject to NIH approval and a data use agreement. Source Data containing the summary values and test results cited in the text (Figs. 2, 5 and 6 and the decay model) are provided with this paper; participant-level values are available under the conditions above.

## CODE AVAILABILITY

Custom Python code used for the analyses will be made publicly available on GitHub and archived at Zenodo upon publication; until then, it is available from the corresponding authors on request. The main analysis pipeline writes a run manifest recording the script version, velocity scale, analysis windows and input file. The code contains no participant data.

## ACKNOWLEDGEMENTS

This research was supported by the Intramural Research Program of the National Institutes of Health (NIH), National Institute on Alcohol Abuse and Alcoholism (project Z01 AA000301). The contributions of the NIH author(s) are considered works of the United States Government. The findings and conclusions presented in this paper are those of the authors and do not necessarily reflect the views of the NIH or the US Department of Health and Human Services.

## AUTHOR CONTRIBUTIONS

Y.J. and D.G. conceived the study. Y.J. designed and performed all analyses, prepared the figures and tables, and wrote the manuscript. P.-H.S. constructed the CRP and alcohol-associated cirrhosis polygenic scores from the cohort’s genome-wide genotype data and performed the initial validation of the CRP score against admission CRP. M.S. extracted the clinical, laboratory and medication data, provided them in coded form and provided the iron polygenic scores. A.A. assisted with curation of the NIAAA clinical data. N.D. provided clinical oversight of the protocols under which the data were collected, contributed to the protocol for this secondary analysis and advised on the inpatient medication data. D.G. supervised the study, contributed to interpretation and revised the manuscript. All authors reviewed and approved the final manuscript.

---

**Extended Data Fig. 1:**
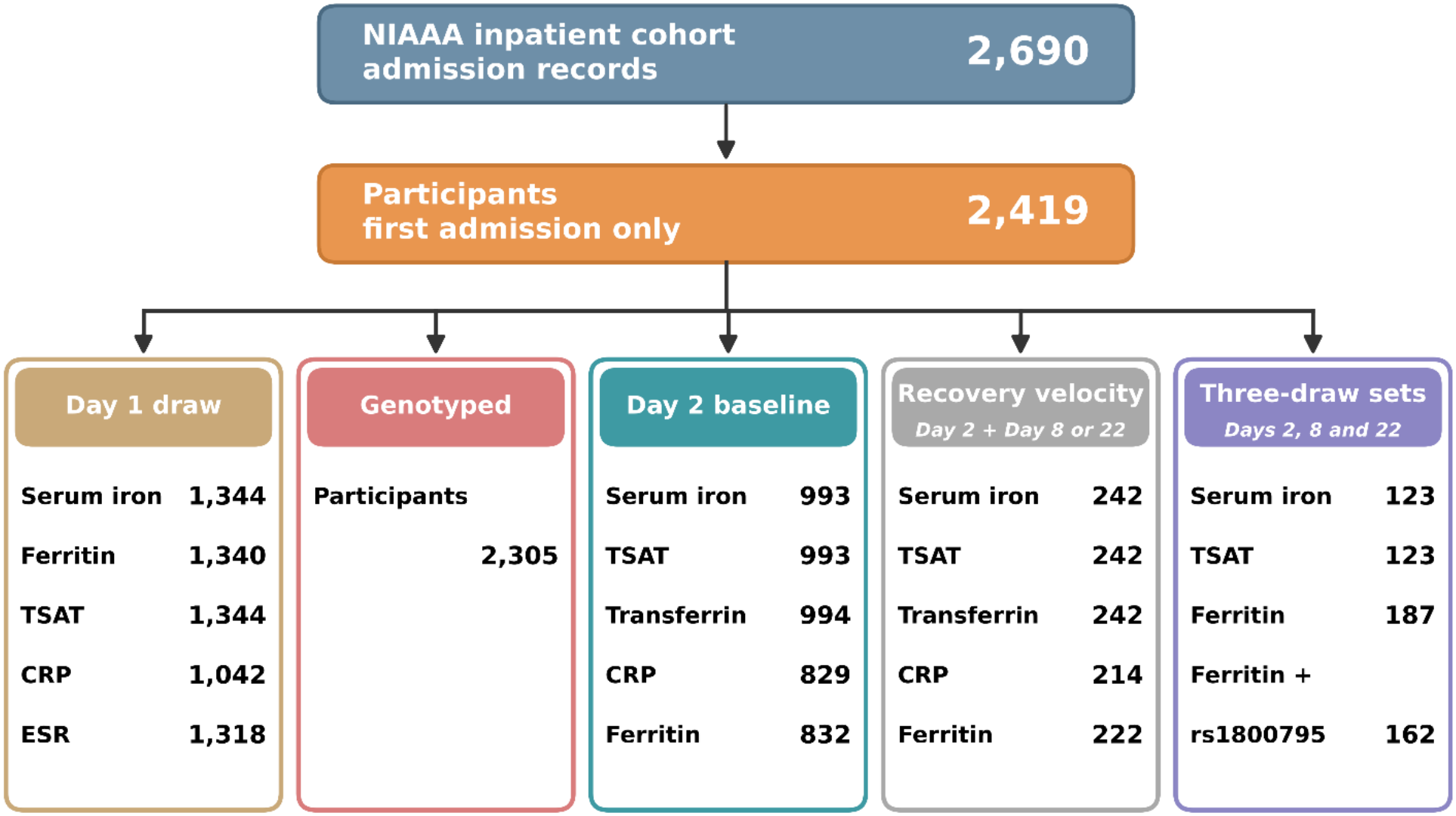
Cohort derivation and per-marker analysis sets. The 2,690 admission records from 2,419 participants are collapsed to one admission per participant (the first admission); no participant is removed. The five boxes are overlapping subsets of the same 2,419 participants, so counts should not be added. Each count is the number of participants with a numeric value for that analyte in that set; values below the assay detection limit are treated as missing. Serum iron, transferrin and transferrin saturation share counts because transferrin saturation is calculated from the other two. Day 1 draw: values at the first draw (transferrin, available for 1,344, is not shown). Genotyped: participants with genotype data. Day 2 baseline: the reference timepoint for the velocity, partial-regression and threshold-status analyses. Recovery velocity: participants with a Day-2 value and at least one value at Day 8 or Day 22, from which β₁ was estimated. Three-draw subsets: values at Days 2, 8 and 22; ‘Ferritin + rs1800795’ is the cohort for the IL6 rs1800795 trajectory analysis. The threshold-status and timescale analyses require all three draws within a single admission and so have smaller counts (Extended Data Table 1). The CRP counts shown are complete-case and exclude below-limit results; retaining those results (at the limit or at half the limit, which gives the same counts) would give 1,084 (Day 1), 1,041 (Day 2) and 218 (recovery velocity). No other index has below-limit values.

**Extended Data Fig. 2:**
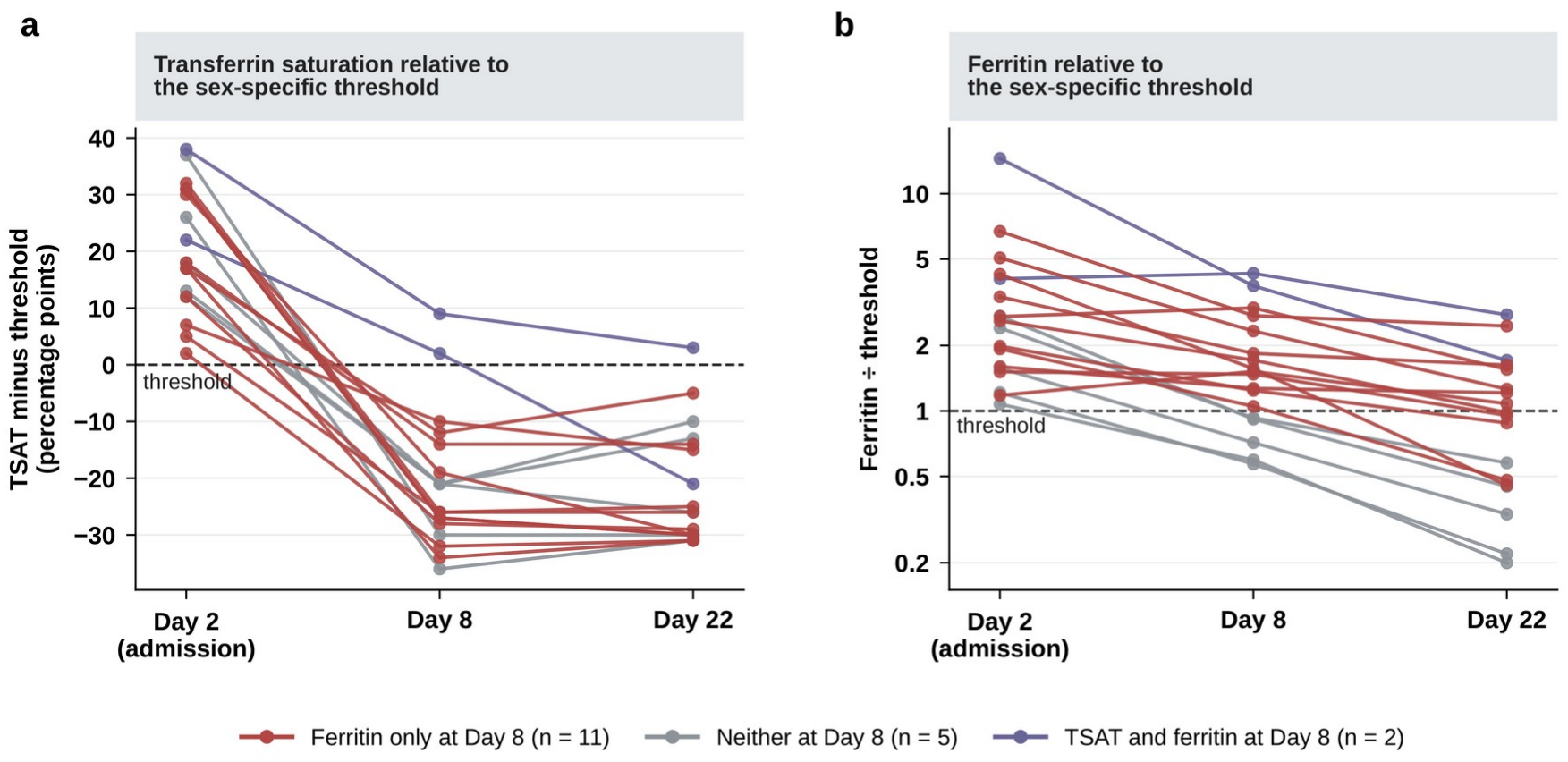
Participants above both thresholds at Day 2. TSAT (a; difference from the sex-specific threshold, percentage points) and ferritin (b; ratio to the sex-specific threshold, log axis) at Days 2, 8 and 22 in the 18 participants of the three-draw set who exceeded both thresholds at Day 2, coloured by state at Day 8: ferritin only (n = 11), neither (n = 5) or both (n = 2). Dashed lines, thresholds (TSAT 50% in men and 45% in women; ferritin 300 and 200 ng/mL). In the 11 participants exceeding only the ferritin threshold at Day 8, Day-8 TSAT was 10–34 percentage points below threshold and Day-8 ferritin was 1.05–2.98 times its threshold. Descriptive; no statistical test was applied.

**Extended Data Fig. 3:**
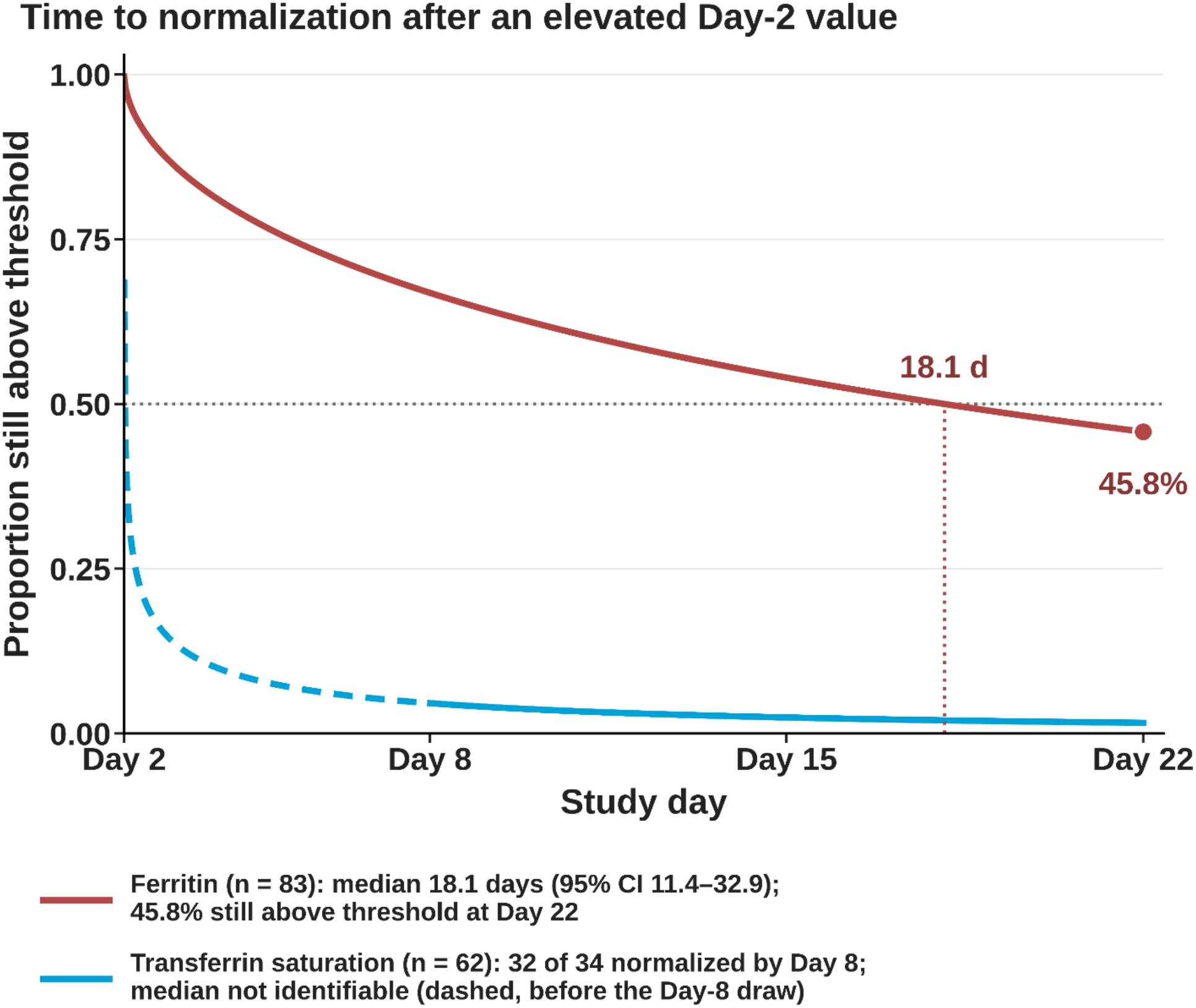
Time to normalization among participants elevated at Day 2. Interval-censored Weibull fit of the time at which an elevated index fell below its sex-specific threshold (ferritin 200 ng/mL in females and 300 ng/mL in males; transferrin saturation 45% and 50%), plotted from Day 2; dotted line, 50%. Each participant’s normalization is known only to lie between consecutive draws, so no trajectory shape is assumed. Ferritin (n = 83): median 18.1 study days (95% CI 11.4–32.9, 400 bootstrap resamples), with 45.8% estimated to remain above threshold at Day 22; Weibull and log-logistic medians differ 1.02-fold. Transferrin saturation (n = 62): the median lies within the first inter-draw interval and is not identifiable (Weibull and log-logistic medians 0.01 and 0.20 days after Day 2, a roughly 16-fold difference), so the curve is dashed over that interval and the index is summarized by the observed proportion normalized by the Day-8 draw (32 of 34, 94%): normalization occurs before Day 8, but the schedule cannot say when within that interval. The first-order decay model of steady state (Methods) was not identified at the participant level and is not shown.

**Extended Data Fig. 4:**
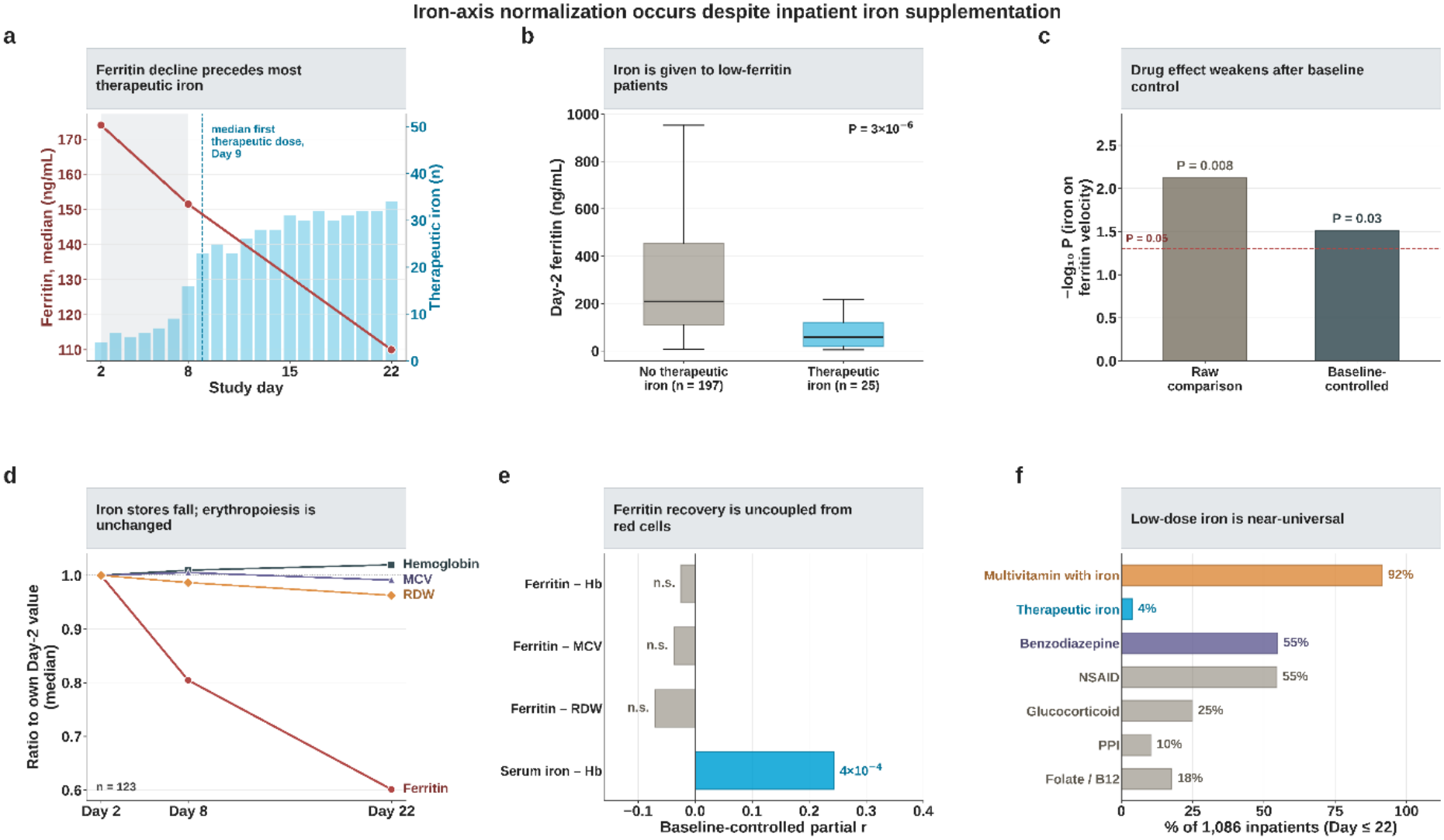
Iron-axis normalization occurs despite inpatient iron supplementation. a, Median ferritin from Day 2 to Day 22 (left axis) and the number of participants receiving therapeutic iron on each study day (bars, right axis). Among the 42 participants who received therapeutic iron by Day 22, the median first dose was on Day 9 (dashed line); the shaded band marks Days 2–8, over which ferritin had already fallen. b, Day-2 ferritin in participants who did (n = 25) and did not (n = 197) receive therapeutic iron by Day 22 among those with ferritin velocity (median 58 versus 210 ng/mL; Mann–Whitney P = 3 × 10⁻⁶); boxes, median and IQR; whiskers, 1.5 × IQR; outliers omitted. c, −log₁₀ P for the association of therapeutic iron with ferritin velocity, unadjusted (P = 0.008) and adjusted for the Day-2 value (P = 0.03; q = 0.12 across 16 marker–exposure tests); dashed line, P = 0.05. d, Ferritin, hemoglobin, mean corpuscular volume and red-cell distribution width at each study day, as the median across participants of each participant’s value divided by their own Day-2 value (participants with all three draws for all four indices); ferritin falls to 0.60 by Day 22 while the red-cell indices stay within 4%. e, Baseline-controlled partial correlations of ferritin velocity with hemoglobin, MCV and RDW velocity (n.s.), and of serum-iron velocity with hemoglobin velocity (P = 4 × 10⁻⁴). f, Percentage of the 1,086 participants with administration records who received each class by Day 22: iron-containing multivitamin 92%, therapeutic iron 4%, benzodiazepine 55%, NSAID 55%, glucocorticoid 25%, proton-pump inhibitor 10%, folate or B12 18%. Per-exposure counts and Benjamini–Hochberg q values across 16 marker–exposure tests are in Supplementary Table 4. All tests are two-sided.

**Extended Data Table 1:**
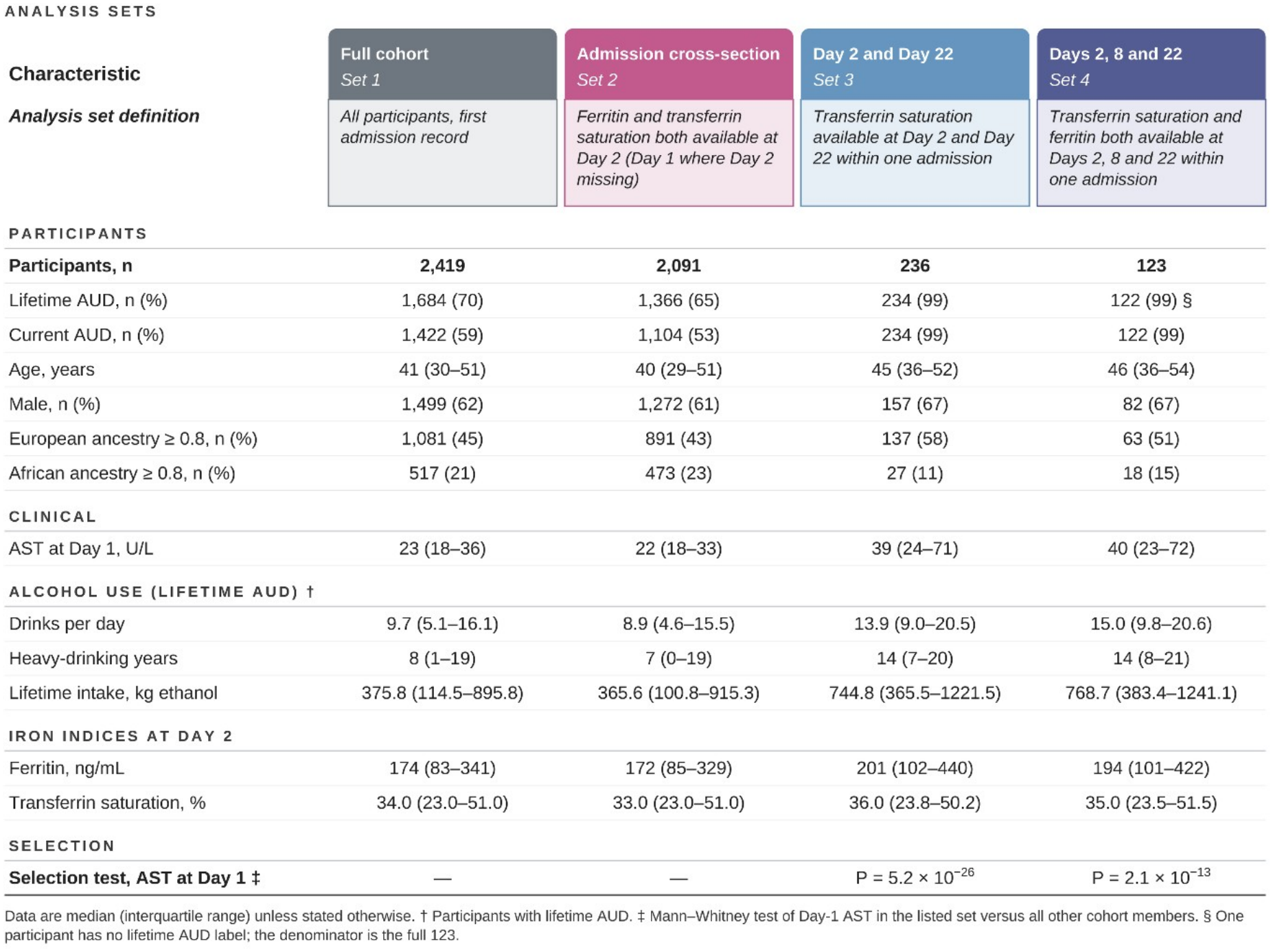
Characteristics of the four analysis sets. Columns are the full cohort (cohort description), the admission cross-section (admission prevalence), the Day 2 and Day 22 set (change in threshold status by Day 22) and the Day 2, 8 and 22 set (threshold status at Days 2, 8 and 22 and normalization timescales). Requiring serial draws selects progressively more severely affected participants, which is why the trajectory conclusions are restricted to inpatient withdrawal. From the full cohort to the three-draw set, median Day-1 AST rises from 23 to 40 U/L, drinks per day from 9.7 to 15.0, lifetime ethanol intake from 376 to 769 kg, age from 41 to 46 years and Day-2 ferritin from 174 to 194 ng/mL; current AUD rises from 59% to 99%, because participants without AUD did not undergo serial phlebotomy. Neither longitudinal set has a control group (of the 236, 234 have lifetime AUD, one is non-AUD and one is unlabeled; of the 123, 122 have lifetime AUD and one is unlabeled), so all trajectory results are within AUD. The two longitudinal sets are not strictly nested: the Day 2 and 22 set requires transferrin saturation only, and the three-draw set transferrin saturation and ferritin. European ancestry ≥ 0.8 rises from 45% to 51–58% and African ancestry ≥ 0.8 falls from 21% to 11–15%; because IL6 −174 C-allele frequency differs roughly tenfold between these groups, genotype analyses are reported within an ancestry stratum. The 2,419 participants correspond to 2,690 admission records (Methods). The paired completed-fraction comparison (Fig. 3d) uses 117 of the 123 three-draw participants, excluding those with no total change. Data are median (interquartile range) unless stated otherwise. †Drinks per day, heavy-drinking years and lifetime ethanol intake are for participants with lifetime AUD. ‡Mann–Whitney test of Day-1 AST in the listed set versus all other cohort members. §One participant has no lifetime AUD label; the denominator is the full 123.

| **ANALYSIS SETS** |  |  |  |  |
| **Characteristic** | **Full cohort**<br>*Set 1* | **Admission cross-section**<br>*Set 2* | **Day 2 and Day 22**<br>*Set 3* | **Days 2, 8 and 22**<br>*Set 4* |
|---|---|---|---|---|
| ***Analysis set definition*** | *All participants, first admission record* | *Ferritin and transferrin saturation both available at Day 2 (Day 1 where Day 2 missing)* | *Transferrin saturation available at Day 2 and Day 22 within one admission* | *Transferrin saturation and ferritin both available at Days 2, 8 and 22 within one admission* |
| **PARTICIPANTS** |  |  |  |  |
| **Participants, n** | **2,419** | **2,091** | **236** | **123** |
| Lifetime AUD, n (%) | 1,684 (70) | 1,366 (65) | 234 (99) | 122 (99) § |
| Current AUD, n (%) | 1,422 (59) | 1,104 (53) | 234 (99) | 122 (99) |
| Age, years | 41 (30–51) | 40 (29–51) | 45 (36–52) | 46 (36–54) |
| Male, n (%) | 1,499 (62) | 1,272 (61) | 157 (67) | 82 (67) |
| European ancestry ≥ 0.8, n (%) | 1,081 (45) | 891 (43) | 137 (58) | 63 (51) |
| African ancestry ≥ 0.8, n (%) | 517 (21) | 473 (23) | 27 (11) | 18 (15) |
| **CLINICAL** |  |  |  |  |
| AST at Day 1, U/L | 23 (18–36) | 22 (18–33) | 39 (24–71) | 40 (23–72) |
| **ALCOHOL USE (LIFETIME AUD) †** |  |  |  |  |
| Drinks per day | 9.7 (5.1–16.1) | 8.9 (4.6–15.5) | 13.9 (9.0–20.5) | 15.0 (9.8–20.6) |
| Heavy-drinking years | 8 (1–19) | 7 (0–19) | 14 (7–20) | 14 (8–21) |
| Lifetime intake, kg ethanol | 375.8 (114.5–895.8) | 365.6 (100.8–915.3) | 744.8 (365.5–1221.5) | 768.7 (383.4–1241.1) |
| **IRON INDICES AT DAY 2** |  |  |  |  |
| Ferritin, ng/mL | 174 (83–341) | 172 (85–329) | 201 (102–440) | 194 (101–422) |
| Transferrin saturation, % | 34.0 (23.0–51.0) | 33.0 (23.0–51.0) | 36.0 (23.8–50.2) | 35.0 (23.5–51.5) |
| **SELECTION** |  |  |  |  |
| **Selection test, AST at Day 1 ‡** | — | — | P = 5.2 × 10<sup>−26</sup> | P = 2.1 × 10<sup>−13</sup> |

Data are median (interquartile range) unless stated otherwise. † Participants with lifetime AUD. ‡ Mann–Whitney test of Day-1 AST in the listed set versus all other cohort members. § One participant has no lifetime AUD label; the denominator is the full 123.

**Extended Data Table 2:**
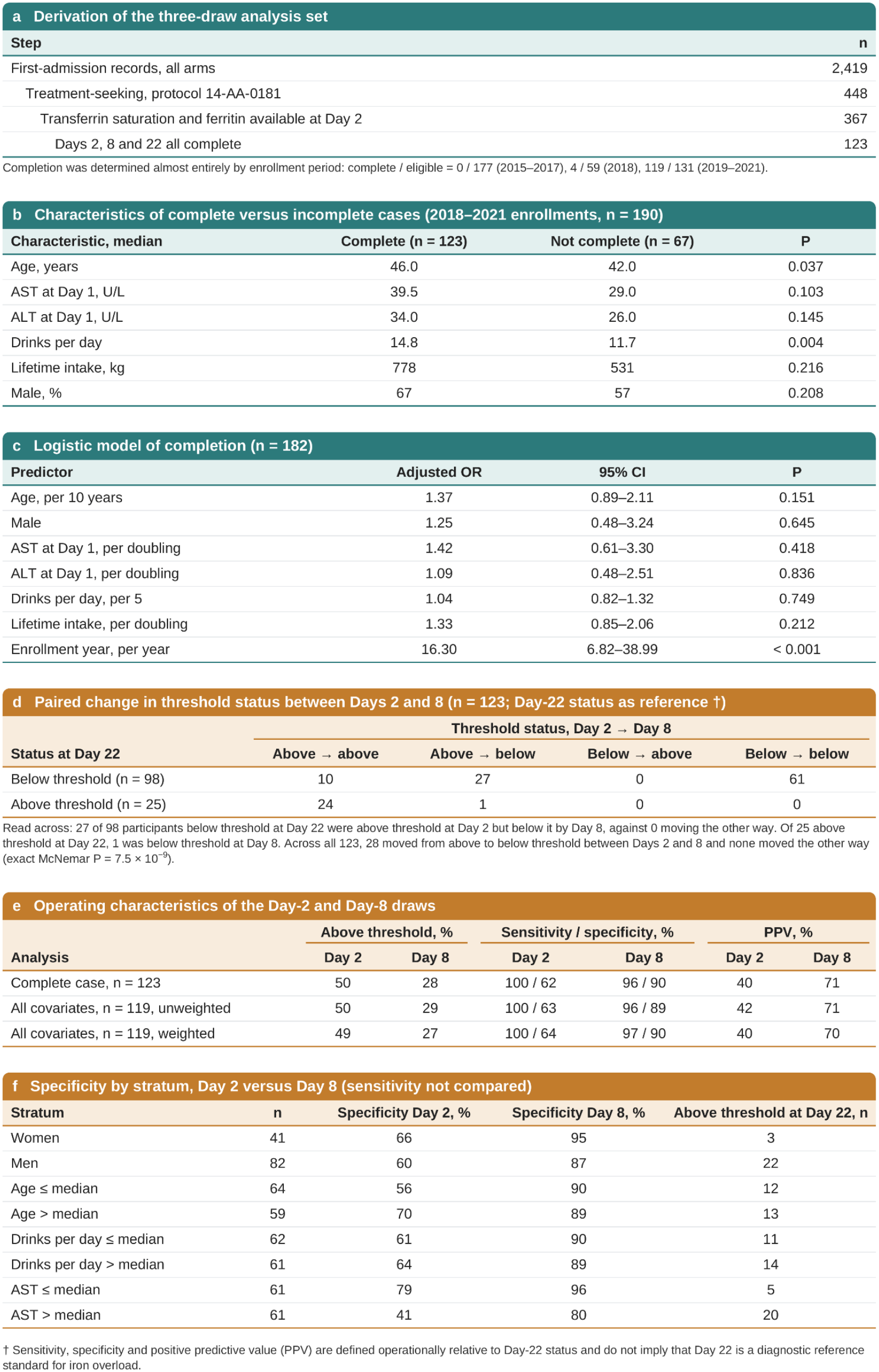
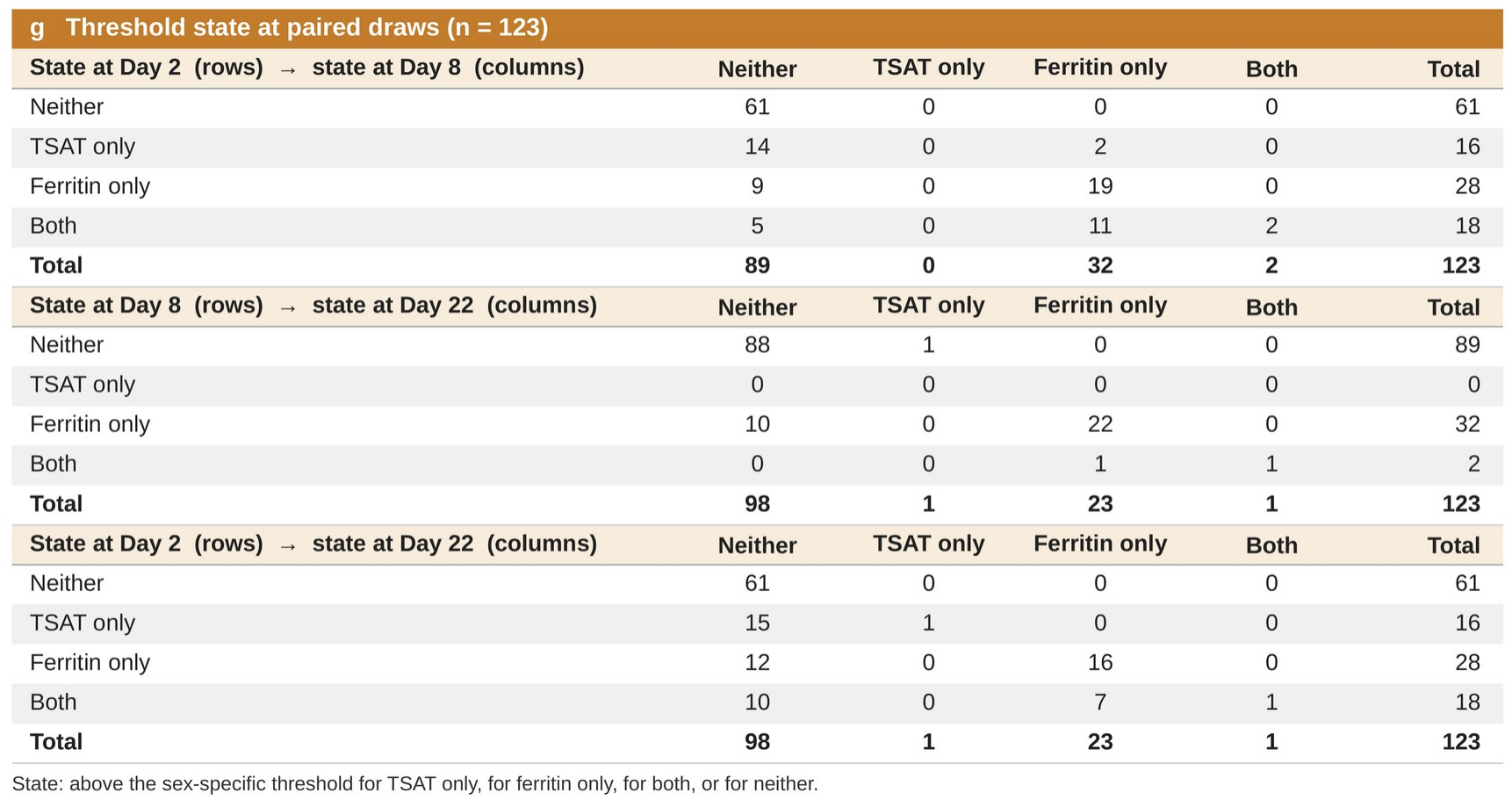
Threshold status at Days 2 and 8 relative to Day 22, and its robustness to selection weighting. a, Derivation of the three-draw set: 2,419 first-admission participants; 448 treatment-seeking participants in protocol 14-AA-0181; 367 with Day-2 transferrin saturation and ferritin; 123 with all three draws. Completion by enrollment period: 0 of 177 (2015–2017), 4 of 59 (2018) and 119 of 131 (2019–2021). b, Completers versus non-completers among 2018–2021 enrollments (n = 123 and 67): age 46 versus 42 years (P = 0.037) and drinks per day 14.8 versus 11.7 (P = 0.004); AST, ALT, lifetime intake and sex did not differ (Mann–Whitney test; Fisher’s exact test for sex). c, Logistic model of completion (n = 182): enrollment year was the dominant predictor (odds ratio 16.3 per year, P < 0.001) and no clinical covariate was associated after adjustment (P ≥ 0.15). d, Paired change in threshold status between Days 2 and 8 relative to Day-22 status (n = 123): 28 participants moved from above to below threshold and none moved the other way (exact McNemar P = 7.5 × 10⁻⁹); of these, 27 remained below threshold at Day 22 and one was above threshold again at Day 22. e, Operating characteristics of the Day-2 and Day-8 draws relative to Day-22 status (proportion above threshold, sensitivity, specificity and positive predictive value), complete-case and with stabilized inverse-probability weights (n = 119; weights 0.65–3.5): weighted specificity 64% to 90% and positive predictive value 40% to 70%. f, Specificity by stratum of sex, age, admission AST and drinks per day; it rose in every stratum, and sensitivity is not compared within strata because some contain three to five Day-22 positives. g, Threshold state (neither, TSAT only, ferritin only, both) at Day 2 against Day 8, Day 8 against Day 22 and Day 2 against Day 22 (n = 123). Of the 34 participants above the TSAT threshold at Day 2, 32 were below it at Day 8; of the 46 above the ferritin threshold, 32 remained above it. Of the 89 participants below both thresholds at Day 8, 88 remained below both at Day 22; of the 34 above threshold at Day 8, 24 remained above threshold. Operating characteristics are defined relative to Day-22 status, an operational comparison between sampling days, not against a diagnostic reference standard such as liver iron measurement.

| **a Derivation of the three-draw analysis set** |  |  |  |  |  |  |
| **Step** | **n** |  |  |  |  |  |
|---|---|---|---|---|---|---|
| First-admission records, all arms | 2,419 |  |  |  |  |  |
| Treatment-seeking, protocol 14-AA-0181 | 448 |  |  |  |  |  |
| Transferrin saturation and ferritin available at Day 2 | 367 |  |  |  |  |  |
| Days 2, 8 and 22 all complete | 123 |  |  |  |  |  |
| **b Characteristics of complete versus incomplete cases (2018–2021 enrollments, n = 190)** |  |  |  |  |  |  |
| **Characteristic, median** | **Complete (n = 123)** | **Not complete (n = 67)** | **P** |  |  |  |
| Age, years | 46.0 | 42.0 | 0.037 |  |  |  |
| AST at Day 1, U/L | 39.5 | 29.0 | 0.103 |  |  |  |
| ALT at Day 1, U/L | 34.0 | 26.0 | 0.145 |  |  |  |
| Drinks per day | 14.8 | 11.7 | 0.004 |  |  |  |
| Lifetime intake, kg | 778 | 531 | 0.216 |  |  |  |
| Male, % | 67 | 57 | 0.208 |  |  |  |
| **c Logistic model of completion (n = 182)** |  |  |  |  |  |  |
| **Predictor** | **Adjusted OR** | **95% CI** | **P** |  |  |  |
| Age, per 10 years | 1.37 | 0.89–2.11 | 0.151 |  |  |  |
| Male | 1.25 | 0.48–3.24 | 0.645 |  |  |  |
| AST at Day 1, per doubling | 1.42 | 0.61–3.30 | 0.418 |  |  |  |
| ALT at Day 1, per doubling | 1.09 | 0.48–2.51 | 0.836 |  |  |  |
| Drinks per day, per 5 | 1.04 | 0.82–1.32 | 0.749 |  |  |  |
| Lifetime intake, per doubling | 1.33 | 0.85–2.06 | 0.212 |  |  |  |
| Enrollment year, per year | 16.30 | 6.82–38.99 | < 0.001 |  |  |  |
| **d Paired change in threshold status between Days 2 and 8 (n = 123; Day-22 status as reference †)** |  |  |  |  |  |  |
|  | **Threshold status, Day 2 → Day 8** |  |  |  |  |  |
| **Status at Day 22** | **Above → above** | **Above → below** | **Below → above** | **Below → below** |  |  |
| Below threshold (n = 98) | 10 | 27 | 0 | 61 |  |  |
| Above threshold (n = 25) | 24 | 1 | 0 | 0 |  |  |
| **e Operating characteristics of the Day-2 and Day-8 draws** |  |  |  |  |  |  |
|  | **Above threshold, %** |  | **Sensitivity / specificity, %** |  | **PPV, %** |  |
| **Analysis** | **Day 2** | **Day 8** | **Day 2** | **Day 8** | **Day 2** | **Day 8** |
| Complete case, n = 123 | 50 | 28 | 100 / 62 | 96 / 90 | 40 | 71 |
| All covariates, n = 119, unweighted | 50 | 29 | 100 / 63 | 96 / 89 | 42 | 71 |
| All covariates, n = 119, weighted | 49 | 27 | 100 / 64 | 97 / 90 | 40 | 70 |
| **f Specificity by stratum, Day 2 versus Day 8 (sensitivity not compared)** |  |  |  |  |  |  |
| **Stratum** | **n** | **Specificity Day 2, %** | **Specificity Day 8, %** | **Above threshold at Day 22, n** |  |  |
| Women | 41 | 66 | 95 | 3 |  |  |
| Men | 82 | 60 | 87 | 22 |  |  |
| Age ≤ median | 64 | 56 | 90 | 12 |  |  |
| Age > median | 59 | 70 | 89 | 13 |  |  |
| Drinks per day ≤ median | 62 | 61 | 90 | 11 |  |  |
| Drinks per day > median | 61 | 64 | 89 | 14 |  |  |
| AST ≤ median | 61 | 79 | 96 | 5 |  |  |
| AST > median | 61 | 41 | 80 | 20 |  |  |
| **g Threshold state at paired draws (n = 123)** |  |  |  |  |  |  |
| **State at Day 2 (rows) → state at Day 8 (columns)** | **Neither** | **TSAT only** | **Ferritin only** | **Both** | **Total** |  |
| Neither | 61 | 0 | 0 | 0 | 61 |  |
| TSAT only | 14 | 0 | 2 | 0 | 16 |  |
| Ferritin only | 9 | 0 | 19 | 0 | 28 |  |
| Both | 5 | 0 | 11 | 2 | 18 |  |
| **Total** | **89** | **0** | **32** | **2** | **123** |  |
| **State at Day 8 (rows) → state at Day 22 (columns)** | **Neither** | **TSAT only** | **Ferritin only** | **Both** | **Total** |  |
| Neither | 88 | 1 | 0 | 0 | 89 |  |
| TSAT only | 0 | 0 | 0 | 0 | 0 |  |
| Ferritin only | 10 | 0 | 22 | 0 | 32 |  |
| Both | 0 | 0 | 1 | 1 | 2 |  |
| **Total** | **98** | **1** | **23** | **1** | **123** |  |
| **State at Day 2 (rows) → state at Day 22 (columns)** | **Neither** | **TSAT only** | **Ferritin only** | **Both** | **Total** |  |
| Neither | 61 | 0 | 0 | 0 | 61 |  |
| TSAT only | 15 | 1 | 0 | 0 | 16 |  |
| Ferritin only | 12 | 0 | 16 | 0 | 28 |  |
| Both | 10 | 0 | 7 | 1 | 18 |  |
| **Total** | **98** | **1** | **23** | **1** | **123** |  |

Completion was determined almost entirely by enrollment period: complete / eligible = 0 / 177 (2015–2017), 4 / 59 (2018), 119 / 131 (2019–2021).
Read across: 27 of 98 participants below threshold at Day 22 were above threshold at Day 2 but below it by Day 8, against 0 moving the other way. Of 25 above threshold at Day 22, 1 was below threshold at Day 8. Across all 123, 28 moved from above to below threshold between Days 2 and 8 and none moved the other way (exact McNemar P = 7.5 × 10<sup>−9</sup>).
† Sensitivity, specificity and positive predictive value (PPV) are defined operationally relative to Day-22 status and do not imply that Day 22 is a diagnostic reference standard for iron overload.
State: above the sex-specific threshold for TSAT only, for ferritin only, for both, or for neither.

