## Supplementary Information for "Transient and persistent heterogeneity in iron indices during abstinence in alcohol use disorder: genetic and clinical associations"

*First admission per participant. Velocity is the three-point slope across Days 2, 8 and 22 (units per day). Raw columns are uncorrected for the Day-2 value; the partial columns remove each index's own Day-2 value from both velocity and driver by linear residualization. Days 8–22 P re-estimates velocity from Days 8 and 22 only, a window that excludes the admission draw.*

**a Indices surviving baseline control, by category**

| Category | Indices tested | Survive baseline control ($q < 0.05$) | of which sign-reversed | of which also on Days 8–22 | Regression to the mean | No raw association |
|---|---|---|---|---|---|---|
| Iron-axis | 4 | 0 | 0 | 0 | 4 | 0 |
| Hepatocellular injury | 3 | 1 | 1 | 1 | 2 | 0 |
| Cholestasis | 3 | 3 | 0 | 0 | 0 | 0 |
| Inflammation | 16 | 4 | 0 | 3 | 1 | 11 |
| All indices | 26 | 8 | 1 | 4 | 7 | 11 |

**b All 26 indices: raw versus baseline-controlled association with Day-1 AST**

| Index | n (velocity) | Tercile n (low/mid/high) | Kruskal–Wallis P | KW q | Brown–Forsythe P | BF q | Pearson r (raw) | Pearson q | Spearman ρ (raw) | Spearman q | Partial r (Day-2 removed) | Partial q | Days 8–22 P (n) | Verdict |
|---|---|---|---|---|---|---|---|---|---|---|---|---|---|---|
| **IRON-AXIS** | | | | | | | | | | | | | | |
| Ferritin | 221 | 74/73/74 | 9.8E−26 | 3.6E−25 | 7.4E−12 | 1.6E−10 | −0.688 | 3.2E−31 | −0.599 | 4.4E−22 | −0.158 | 0.054 | 0.25 (186) | regression to the mean |
| Serum iron | 239 | 80/79/80 | 8.0E−36 | 6.9E−35 | 1.0E−05 | 2.4E−05 | −0.217 | 0.002 | −0.285 | 1.7E−05 | +0.046 | 0.622 | 0.533 (122) | regression to the mean |
| Transferrin saturation | 239 | 80/79/80 | 3.5E−35 | 2.3E−34 | 3.9E−08 | 2.0E−07 | −0.250 | 2.7E−04 | −0.327 | 5.9E−07 | −0.007 | 0.920 | 0.0889 (122) | regression to the mean |
| Transferrin | 239 | 80/81/78 | 5.0E−11 | 1.0E−10 | 0.039 | 0.054 | +0.154 | 0.032 | +0.253 | 1.5E−04 | +0.133 | 0.094 | 0.201 (122) | regression to the mean |
| **HEPATOCELLULAR INJURY** | | | | | | | | | | | | | | |
| ALT | 271 | 93/89/89 | 5.8E−21 | 1.9E−20 | 8.9E−08 | 2.9E−07 | −0.143 | 0.032 | −0.538 | 4.7E−21 | +0.250 | 1.6E−04 | 0.0251 (191) | survives but sign-reversed |
| AST | 273 | 93/91/89 | 3.0E−34 | 1.6E−33 | 2.4E−11 | 2.1E−10 | −0.711 | 6.9E−42 | −0.784 | 9.8E−57 | +0.070 | 0.385 | 0.234 (191) | regression to the mean |
| GGT | 267 | 89/89/89 | 3.3E−44 | 4.3E−43 | 1.2E−11 | 1.6E−10 | −0.582 | 1.1E−24 | −0.704 | 3.7E−40 | −0.047 | 0.605 | 0.168 (192) | regression to the mean |
| **CHOLESTASIS** | | | | | | | | | | | | | | |
| Alkaline phosphatase | 391 | 138/126/127 | 9.6E−21 | 2.8E−20 | 5.1E−09 | 3.3E−08 | −0.345 | 8.7E−12 | −0.278 | 6.9E−08 | −0.163 | 0.004 | 0.587 (193) | survives |
| Total bilirubin | 367 | 146/119/102 | 1.1E−52 | 2.9E−51 | 5.4E−08 | 2.2E−07 | −0.436 | 1.3E−17 | −0.520 | 8.0E−26 | −0.287 | 3.0E−07 | 0.0597 (163) | survives |
| Direct bilirubin | 219 | 101/73/45 | 3.4E−31 | 1.5E−30 | 5.8E−08 | 2.2E−07 | −0.410 | 8.5E−10 | −0.548 | 5.5E−18 | −0.257 | 5.1E−04 | 0.271 (99) | survives |
| **INFLAMMATION** | | | | | | | | | | | | | | |
| CRP | 213 | 76/69/68 | 2.1E−11 | 4.5E−11 | 1.7E−06 | 4.8E−06 | −0.044 | 0.590 | −0.014 | 0.842 | +0.010 | 0.915 | 0.449 (178) | *no raw association* |
| Mean platelet volume | 386 | 139/123/124 | 0.034 | 0.037 | 0.001 | 0.003 | −0.094 | 0.101 | −0.032 | 0.576 | −0.078 | 0.205 | 0.587 (125) | *no raw association* |
| White-cell count | 516 | 173/172/171 | 5.0E−17 | 1.2E−16 | 0.063 | 0.078 | +0.369 | 2.3E−17 | +0.366 | 2.7E−17 | +0.309 | 2.0E−11 | 2.7E−07 (127) | survives ★ (also on Days 8–22) |
| Neutrophils (abs) | 163 | 55/54/54 | 8.5E−04 | 0.001 | 0.001 | 0.002 | +0.192 | 0.028 | +0.229 | 0.005 | +0.164 | 0.094 | | regression to the mean |
| Lymphocytes (abs) | 163 | 56/53/54 | 3.1E−04 | 4.2E−04 | 0.010 | 0.017 | +0.124 | 0.159 | +0.204 | 0.013 | +0.047 | 0.678 | | *no raw association* |
| Monocytes (abs) | 163 | 55/54/54 | 9.2E−05 | 1.3E−04 | 0.061 | 0.078 | +0.273 | 0.001 | +0.207 | 0.012 | +0.258 | 0.003 | | survives |
| Platelet count | 304 | 102/101/101 | 6.5E−18 | 1.7E−17 | 0.022 | 0.036 | +0.398 | 2.4E−12 | +0.481 | 2.5E−18 | +0.240 | 1.5E−04 | 0.000625 (127) | survives ★ (also on Days 8–22) |
| Eosinophils (abs) | 163 | 57/56/50 | 0.001 | 0.002 | 0.568 | 0.590 | +0.045 | 0.614 | +0.358 | 6.4E−06 | +0.041 | 0.685 | | *no raw association* |
| Eosinophils (%) | 163 | 59/53/51 | 8.8E−10 | 1.5E−09 | 0.988 | 0.988 | +0.156 | 0.076 | +0.275 | 7.2E−04 | +0.014 | 0.915 | | *no raw association* |
| Monocytes (%) | 163 | 55/54/54 | 3.2E−10 | 6.0E−10 | 0.106 | 0.126 | +0.081 | 0.376 | −0.075 | 0.421 | +0.155 | 0.105 | | *no raw association* |
| Neutrophils (%) | 163 | 55/54/54 | 1.9E−06 | 2.9E−06 | 0.039 | 0.054 | +0.015 | 0.846 | +0.026 | 0.771 | +0.043 | 0.685 | | *no raw association* |
| Lymphocytes (%) | 163 | 55/55/53 | 4.0E−04 | 5.2E−04 | 0.146 | 0.159 | −0.111 | 0.204 | −0.070 | 0.441 | −0.143 | 0.136 | | *no raw association* |
| Basophils (%) | 163 | 57/55/51 | 2.8E−07 | 4.6E−07 | 0.033 | 0.051 | +0.035 | 0.683 | +0.057 | 0.532 | +0.124 | 0.201 | | *no raw association* |
| Immature granulocytes (%) | 136 | 73/25/38 | 0.003 | 0.004 | 0.144 | 0.159 | +0.066 | 0.523 | +0.139 | 0.140 | +0.080 | 0.513 | | *no raw association* |
| Immature granulocytes (abs) | 136 | 77/31/28 | 0.043 | 0.044 | 0.004 | 0.007 | +0.146 | 0.131 | +0.185 | 0.043 | +0.141 | 0.187 | | *no raw association* |
| ESR | 212 | 73/74/65 | 0.232 | 0.232 | 2.1E−06 | 5.4E−06 | +0.231 | 0.002 | +0.237 | 8.5E−04 | +0.294 | 1.2E−04 | 0.001 (179) | survives ★ (also on Days 8–22) |

*Green = survives baseline control (partial $q < 0.05$). Amber = survives but with its sign reversed relative to the raw association, a residualization pattern that is not counted as support. Grey = no raw association. "★ also on Days 8–22" = the partial association persists when velocity is re-estimated from Days 8 to 22 ($P < 0.05$).*

*q values are Benjamini–Hochberg across the 26 indices within each column. Days 8–22 P is shown only where at least 30 participants had all three draws; differential-count indices were rarely drawn at Day 8.*

*Terciles are of each index's own Day-2 value, so the Kruskal–Wallis and Brown–Forsythe columns partly reflect regression to the mean and are reported for continuity, not as evidence of a driver effect. Raw correlations use participants with a computable velocity and a Day-1 AST.*

**Supplementary Table 1 | Recovery velocity of 26 indices against Day-1 AST, before and after control for the Day-2 value.** First admission per participant. Velocity is the three-point ordinary-least-squares slope across Days 2, 8 and 22 (units per day); the driver is Day-1 AST. a, Number of indices in each category that survived baseline control (partial $q < 0.05$), of which sign-reversed or also detected with the Days 8–22 estimator, and the number classified as regression to the mean or as having no raw association. b, All 26 indices: tercile sizes of the Day-2 value, Kruskal–Wallis and Brown–Forsythe tests across terciles, raw Pearson and Spearman correlations of velocity with Day-1 AST, the partial correlation after removing each index's own Day-2 value from both velocity and driver by linear residualization, and the P value with velocity re-estimated from Days 8 and 22 only, a window that excludes the admission draw. Green, survives baseline control; amber, survives with its sign reversed relative to the raw association, a residualization pattern not counted as support; grey, no raw association; ★, the partial association persists under the Days 8–22 estimator ($P < 0.05$). q values are Benjamini–Hochberg across the 26 indices within each column. Days 8–22 P is shown where at least 30 participants had all three draws. Terciles are of each index's own Day-2 value, so the Kruskal–Wallis and Brown–Forsythe columns partly reflect regression to the mean and are reported for continuity, not as evidence of a driver effect. Results with Day-1 ALT as the driver are in Source Data.

**a Admission CRP and Days 8–22 velocity, five indices**

| Index / subset | Adjustment | n | Partial r | P | q |
| --- | --- | --- | --- | --- | --- |
| Ferritin | age, sex | 187 | −0.31 | 1.2E−05 | 5.9E−05 |
| CRP | age, sex | 179 | −0.08 | 0.299 | 0.53 |
| Transferrin saturation | age, sex | 187 | −0.05 | 0.534 | 0.53 |
| Serum iron | age, sex | 187 | −0.05 | 0.527 | 0.53 |
| Transferrin | age, sex | 187 | +0.05 | 0.494 | 0.53 |

**b Ferritin: sensitivity analyses**

| Index / subset | Adjustment | n | Partial r | P | q |
| --- | --- | --- | --- | --- | --- |
| Raw slope, + admission ferritin | age, sex, log Day-2 ferritin | 186 | −0.28 | 9.0E−05 | |
| Raw slope, + Day-8 ferritin | age, sex, log Day-8 ferritin | 187 | −0.27 | 2.5E−04 | |
| Log slope | age, sex | 187 | −0.19 | 0.009 | |
| Log slope, + admission ferritin | age, sex, log Day-2 ferritin | 186 | −0.15 | 0.046 | |

**c Ferritin by admission-ferritin level**

| Index / subset | Adjustment | n | Partial r | P | q |
| --- | --- | --- | --- | --- | --- |
| Admission-ferritin quartile 1 | age, sex | 47 | −0.05 | 0.733 | |
| Admission-ferritin quartile 2 | age, sex | 46 | −0.25 | 0.100 | |
| Admission-ferritin quartile 3 | age, sex | 48 | −0.09 | 0.534 | |
| Admission-ferritin quartile 4 | age, sex | 45 | −0.58 | 2.5E−05 | |
| CRP × top-quartile interaction (> 421 ng/mL) | age, sex | 186 | | 4.9E−11 | |
| Top tertile of admission ferritin | age, sex | 62 | −0.45 | 2.2E−04 | |

$P < 0.05$

*Interaction row reports the P value of the CRP × top-quartile term in a linear model with age and sex.*

**Supplementary Table 2 | Exploratory analysis of admission CRP and Days 8–22 ferritin recovery velocity.** First admission per participant. Velocity is the Days 8–22 slope (units per day), which shares no measurement with the Day-2 predictor. Values are partial correlations of log Day-2 CRP with velocity, adjusted for age and sex unless stated. a, Five indices; q is Benjamini–Hochberg across the five. b, Sensitivity analyses for ferritin: adjustment for log admission (Day-2) or Day-8 ferritin, and velocity on the log scale. c, Ferritin within quartiles and the top tertile of admission ferritin, and the CRP × top-quartile interaction, for which the P value of the interaction term in a linear model with age and sex is shown. Shaded rows, $P < 0.05$. The analysis is exploratory: the association is concentrated in participants with the highest admission ferritin and is weaker on the log scale.

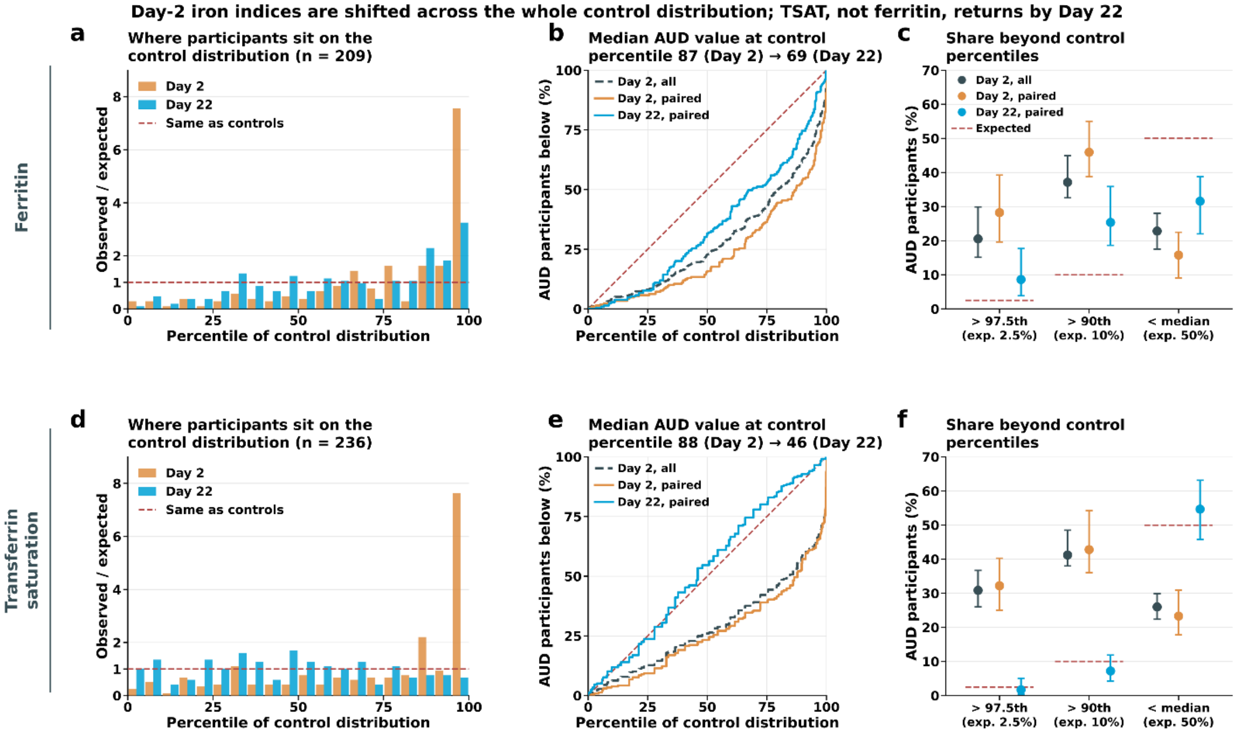


**Supplementary Fig. 1 | Ferritin and transferrin saturation shift differently relative to the control distribution during abstinence.**

Each iron-index value in participants with alcohol use disorder (AUD) was converted to its percentile within the sex-specific distribution of Day-1 values in non-treatment-seeking controls without lifetime AUD. Within each sex, the control distribution was reweighted to match the age and race composition of the AUD group, and percentile ranks were calculated using a mid-rank weighted empirical cumulative distribution function (probability integral transform). If AUD and control values followed the same distribution, the resulting percentiles would be uniformly distributed. One record per participant (first admission). **a–c**, Ferritin; **d–f**, transferrin saturation (TSAT).

**a,d,** Observed-to-expected ratios of AUD participants across 5-percentile bins of the control distribution at Day 2 (orange) and Day 22 (blue), restricted to participants with both measurements (ferritin, n = 209; TSAT, n = 236). A ratio of 1 (red dashed line) indicates the frequency expected under the control distribution; values above 1 indicate overrepresentation.

**b,e,** Cumulative percentage of AUD participants below each control percentile, shown for all participants with a Day-2 measurement (dashed dark line), the paired subset at Day 2 (orange) and the same subset at Day 22 (blue). The red diagonal indicates the distribution expected if AUD and control values were identical; curves below the diagonal indicate a shift toward higher values. The median AUD value moved from the 87th to the 69th control percentile for ferritin (b) and from the 88th to the 46th percentile for TSAT (e) between Days 2 and 22.

**c,f,** Percentage of AUD participants above the control 97.5th and 90th percentiles or below the control median, shown for all Day-2 participants (dark grey), the paired subset at Day 2 (orange) and the paired subset at Day 22 (blue). Red dashed lines indicate the expected proportions under the control distribution (2.5%, 10% and 50%, respectively). Points represent observed percentages; error bars indicate 95% bootstrap confidence intervals from 1,000 resamples of control and AUD participants.

Together, these analyses show that TSAT shifts toward the control distribution during abstinence, whereas ferritin remains enriched at higher control percentiles at Day 22. The paired comparisons distinguish longitudinal changes from differences in cohort composition.

**Supplementary Table 3 | Candidate-locus genotype, ancestry structure, Day-2 level and Days 8–22 recovery velocity.** First admission per participant. a, Mean continental ancestry proportions by IL6 rs1800795 genotype and C-allele frequency by ancestry stratum; genotype is strongly structured by ancestry (Kruskal–Wallis $P = 1.8 \times 10^{-125}$). b, Day-2 level regressed on minor-allele count (0, 1 or 2; additive model) at five candidate loci in all ancestries, adjusted for age, sex and the five non-European ancestry proportions, with heteroscedasticity-consistent (HC3) standard errors. CRP and ferritin were analyzed on the natural-log scale, and their effects are given as percentage difference per allele; other indices are in their own units per allele. q values are Benjamini–Hochberg across the 30 locus–index combinations, and shaded rows have $q < 0.05$: rs1800795 and rs1205 with CRP, HFE C282Y with transferrin and HFE H63D with transferrin saturation. Heterozygote and minor-homozygote contrasts against the major homozygote are from a genotypic model with the same covariates. c, Days 8–22 recovery velocity, which excludes the admission draw, regressed on minor-allele count with adjustment for age, sex and ancestry; no association survived correction across the 30 locus–index tests (smallest $P = 0.035$, $q = 0.63$). Day-2 values are not adjusted for in c because they may mediate a genetic effect.

### a Ancestry structure of IL6 rs1800795

| Genotype | n | Mean European proportion | Mean African proportion |
| --- | ---: | ---: | ---: |
| GG | 1,417 | 0.39 | 0.49 |
| CG | 686 | 0.77 | 0.15 |
| CC | 182 | 0.90 | 0.05 |

*Kruskal–Wallis test of European proportion across genotypes:* $P = 1.8 \times 10^{-125}$

| Ancestry stratum | n | C-allele frequency |
| --- | ---: | ---: |
| European ≥ 0.8 | 996 | 0.404 |
| African ≥ 0.8 | 480 | 0.047 |
| Admixed / other | 806 | 0.124 |
| All genotyped | 2,285 | 0.230 |

*Ancestry proportions were unavailable for three genotyped participants, who are counted in 'All genotyped' only.*

### b Day-2 (admission) level, per minor allele (additive model)

| Locus | Index (effect unit) | n | n (0 / 1 / 2 minor alleles) | Effect per allele | 95% CI lower | 95% CI upper | P | q | Het. vs ref. | P | Hom. vs ref. | P |
| --- | --- | ---: | :---: | ---: | ---: | ---: | ---: | ---: | ---: | ---: | ---: | ---: |
| IL6 rs1800795 | Ferritin (%) | 794 | 451 / 264 / 79 | −7.78 | −19.12 | 5.15 | 0.227 | 0.442 | −10.12 | 0.198 | −13.12 | 0.380 |
| IL6 rs1800795 | CRP (%) | 1,002 | 552 / 350 / 100 | 25.76 | 8.06 | 46.35 | 0.003 | 0.031 | 18.08 | 0.101 | 66.76 | 0.004 |
| IL6 rs1800795 | Serum iron (µg/dL) | 978 | 545 / 339 / 94 | −2.55 | −9.62 | 4.52 | 0.480 | 0.720 | 5.65 | 0.272 | −12.28 | 0.122 |
| IL6 rs1800795 | Transferrin saturation (% points) | 978 | 545 / 339 / 94 | −0.16 | −2.67 | 2.34 | 0.900 | 0.924 | 1.55 | 0.350 | −1.82 | 0.542 |
| IL6 rs1800795 | Transferrin (mg/dL) | 979 | 546 / 339 / 94 | −0.59 | −5.36 | 4.18 | 0.808 | 0.924 | 0.71 | 0.827 | −2.33 | 0.676 |
| IL6 rs1800795 | Mean platelet volume (fL) | 711 | 405 / 235 / 71 | −0.04 | −0.14 | 0.06 | 0.444 | 0.701 | 0.06 | 0.466 | −0.16 | 0.129 |
| HFE H63D rs1799945 | Ferritin (%) | 801 | 653 / 140 / 8 | 2.84 | −14.65 | 23.92 | 0.768 | 0.924 | −1.11 | 0.919 | 43.14 | 0.212 |

| Locus | Index (effect unit) | n | n (0 / 1 / 2 minor alleles) | Effect per allele | 95% CI lower | 95% CI upper | P | q | Het. vs ref. | P | Hom. vs ref. | P |
|---|---|---|---|---|---|---|---|---|---|---|---|---|
| HFE H63D rs1799945 | CRP (%) | 1,010 | 810 / 187 / 13 | −8.95 | −25.54 | 11.33 | 0.361 | 0.601 | −11.74 | 0.274 | 0.69 | 0.987 |
| HFE H63D rs1799945 | Serum iron (µg/dL) | 989 | 796 / 180 / 13 | 12.95 | 2.33 | 23.57 | 0.017 | 0.101 | 14.96 | 0.014 | 13.74 | 0.531 |
| HFE H63D rs1799945 | Transferrin saturation (% points) | 989 | 796 / 180 / 13 | 5.00 | 1.46 | 8.53 | 0.006 | 0.042 | 5.41 | 0.007 | 7.53 | 0.322 |
| HFE H63D rs1799945 | Transferrin (mg/dL) | 990 | 797 / 180 / 13 | −5.58 | −11.93 | 0.77 | 0.085 | 0.255 | −4.14 | 0.287 | −19.84 | 0.028 |
| HFE H63D rs1799945 | Mean platelet volume (fL) | 715 | 585 / 123 / 7 | −0.04 | −0.20 | 0.11 | 0.587 | 0.793 | −0.06 | 0.498 | 0.04 | 0.893 |
| HFE C282Y rs1800562 | Ferritin (%) | 802 | 726 / 72 / 4 | −1.03 | −20.11 | 22.60 | 0.924 | 0.924 | −6.43 | 0.599 | 56.17 | 0.171 |
| HFE C282Y rs1800562 | CRP (%) | 1,011 | 918 / 86 / 7 | 16.25 | −12.37 | 54.22 | 0.296 | 0.523 | 33.14 | 0.082 | −37.42 | 0.382 |
| HFE C282Y rs1800562 | Serum iron (µg/dL) | 990 | 893 / 90 / 7 | −14.35 | −27.75 | −0.95 | 0.036 | 0.143 | −18.13 | 0.016 | −6.39 | 0.837 |
| HFE C282Y rs1800562 | Transferrin saturation (% points) | 990 | 893 / 90 / 7 | −0.73 | −5.77 | 4.31 | 0.775 | 0.924 | −2.56 | 0.355 | 9.32 | 0.447 |
| HFE C282Y rs1800562 | Transferrin (mg/dL) | 991 | 894 / 90 / 7 | −14.18 | −22.71 | −5.65 | 0.001 | 0.017 | −10.45 | 0.033 | −50.43 | 0.003 |
| HFE C282Y rs1800562 | Mean platelet volume (fL) | 716 | 656 / 57 / 3 | 0.14 | −0.08 | 0.35 | 0.218 | 0.442 | 0.13 | 0.316 | 0.35 | 0.497 |
| PNPLA3 rs738409 | Ferritin (%) | 801 | 509 / 252 / 40 | 14.63 | 0.75 | 30.42 | 0.038 | 0.143 | 19.07 | 0.032 | 19.80 | 0.327 |
| PNPLA3 rs738409 | CRP (%) | 1,010 | 637 / 324 / 49 | 11.35 | −4.55 | 29.88 | 0.171 | 0.398 | 7.13 | 0.480 | 36.62 | 0.154 |
| PNPLA3 rs738409 | Serum iron (µg/dL) | 989 | 623 / 319 / 47 | −0.66 | −8.54 | 7.22 | 0.870 | 0.924 | 4.02 | 0.407 | −13.51 | 0.218 |
| PNPLA3 rs738409 | Transferrin saturation (% points) | 989 | 623 / 319 / 47 | 0.15 | −2.45 | 2.75 | 0.909 | 0.924 | 1.10 | 0.479 | −2.16 | 0.585 |
| PNPLA3 rs738409 | Transferrin (mg/dL) | 990 | 623 / 320 / 47 | −1.45 | −6.17 | 3.28 | 0.548 | 0.783 | −0.67 | 0.818 | −4.91 | 0.470 |
| PNPLA3 rs738409 | Mean platelet volume (fL) | 715 | 453 / 225 / 37 | 0.07 | −0.04 | 0.17 | 0.236 | 0.442 | 0.02 | 0.750 | 0.23 | 0.114 |
| CRP rs1205 | Ferritin (%) | 802 | 423 / 291 / 88 | −2.65 | −12.15 | 7.88 | 0.608 | 0.793 | −3.15 | 0.699 | −4.74 | 0.666 |
| CRP rs1205 | CRP (%) | 1,011 | 529 / 379 / 103 | −19.29 | −28.90 | −8.37 | $9.3 \times 10^{-4}$ | 0.017 | −18.39 | 0.028 | −35.64 | 0.002 |
| CRP rs1205 | Serum iron (µg/dL) | 990 | 517 / 374 / 99 | −5.76 | −12.31 | 0.78 | 0.084 | 0.255 | −4.72 | 0.295 | −12.72 | 0.103 |
| CRP rs1205 | Transferrin saturation (% points) | 990 | 517 / 374 / 99 | −2.23 | −4.32 | −0.15 | 0.036 | 0.143 | −1.84 | 0.206 | −4.92 | 0.047 |
| CRP rs1205 | Transferrin (mg/dL) | 991 | 517 / 374 / 100 | 2.75 | −1.20 | 6.69 | 0.173 | 0.398 | 3.72 | 0.204 | 4.38 | 0.330 |
| CRP rs1205 | Mean platelet volume (fL) | 716 | 380 / 260 / 76 | −0.07 | −0.16 | 0.03 | 0.159 | 0.398 | −0.08 | 0.249 | −0.12 | 0.259 |

*Shaded rows: $q < 0.05$. Effects for ferritin and CRP are percentage differences per allele from models on the natural-log scale; effects for the other indices are in the units shown. Het., heterozygote; Hom., minor homozygote; ref., major homozygote. rs1800795 dosage is from the imputed file; rs1205 and rs1799945 were genotyped directly on the array; rs1800562 and rs738409 were genotyped directly or, in samples typed on the OmniExpress array, imputed (Methods).*

### c Days 8–22 recovery velocity (excludes the admission draw), per minor allele

| Locus | Index (unit per day) | n | Group sizes (0 / 1 / 2 minor alleles) | β per allele | 95% CI lower | 95% CI upper | P | q |
|---|---|---|---|---|---|---|---|---|
| IL6 rs1800795 (−174G>C) | Ferritin (ng/mL/day) | 162 | 92/50/20 | −1.090 | −3.52 | 1.34 | 0.376 | 0.866 |
| IL6 rs1800795 (−174G>C) | Transferrin saturation (%/day) | 120 | 69/36/15 | −0.067 | −0.22 | 0.09 | 0.406 | 0.866 |
| IL6 rs1800795 (−174G>C) | Serum iron (µg/dL/day) | 120 | 69/36/15 | −0.113 | −0.71 | 0.48 | 0.708 | 0.866 |
| IL6 rs1800795 (−174G>C) | CRP (mg/L/day) | 157 | 90/48/19 | −0.125 | −0.25 | 0.00 | 0.042 | 0.632 |
| IL6 rs1800795 (−174G>C) | Transferrin (mg/dL/day) | 120 | 69/36/15 | 0.399 | −0.11 | 0.91 | 0.126 | 0.841 |

| Locus | Index (unit per day) | n | Group sizes (0 / 1 / 2 minor alleles) | β per allele | 95% CI lower | 95% CI upper | P | q |
|---|---|---:|:---:|---:|---:|---:|---:|---:|
| IL6 rs1800795 (−174G>C) | Mean platelet volume (fL/day) | 122 | 71/36/15 | −0.002 | −0.01 | 0.01 | 0.685 | 0.866 |
| HFE H63D rs1799945 | Ferritin (ng/mL/day) | 165 | 128/37/0 | 1.814 | −1.94 | 5.56 | 0.341 | 0.866 |
| HFE H63D rs1799945 | Transferrin saturation (%/day) | 123 | 94/29/0 | 0.167 | −0.07 | 0.40 | 0.159 | 0.841 |
| HFE H63D rs1799945 | Serum iron (µg/dL/day) | 123 | 94/29/0 | 0.666 | −0.21 | 1.54 | 0.135 | 0.841 |
| HFE H63D rs1799945 | CRP (mg/L/day) | 160 | 124/36/0 | −0.038 | −0.22 | 0.15 | 0.685 | 0.866 |
| HFE H63D rs1799945 | Transferrin (mg/dL/day) | 123 | 94/29/0 | 0.536 | −0.23 | 1.30 | 0.168 | 0.841 |
| HFE H63D rs1799945 | Mean platelet volume (fL/day) | 125 | 97/28/0 | 0.003 | −0.01 | 0.02 | 0.684 | 0.866 |
| HFE C282Y rs1800562 | Ferritin (ng/mL/day) | 165 | 152/13/0 | 0.931 | −4.47 | 6.33 | 0.734 | 0.866 |
| HFE C282Y rs1800562 | Transferrin saturation (%/day) | 123 | 110/13/0 | 0.087 | −0.21 | 0.38 | 0.562 | 0.866 |
| HFE C282Y rs1800562 | Serum iron (µg/dL/day) | 123 | 110/13/0 | 0.340 | −0.77 | 1.45 | 0.546 | 0.866 |
| HFE C282Y rs1800562 | CRP (mg/L/day) | 160 | 147/13/0 | −0.120 | −0.38 | 0.14 | 0.369 | 0.866 |
| HFE C282Y rs1800562 | Transferrin (mg/dL/day) | 123 | 110/13/0 | −0.326 | −1.30 | 0.64 | 0.507 | 0.866 |
| HFE C282Y rs1800562 | Mean platelet volume (fL/day) | 125 | 112/13/0 | 0.007 | −0.01 | 0.03 | 0.464 | 0.866 |
| PNPLA3 rs738409 | Ferritin (ng/mL/day) | 165 | 101/56/8 | −2.787 | −5.38 | −0.20 | 0.035 | 0.632 |
| PNPLA3 rs738409 | Transferrin saturation (%/day) | 123 | 72/45/6 | −0.039 | −0.21 | 0.13 | 0.649 | 0.866 |
| PNPLA3 rs738409 | Serum iron (µg/dL/day) | 123 | 72/45/6 | −0.135 | −0.77 | 0.50 | 0.674 | 0.866 |
| PNPLA3 rs738409 | CRP (mg/L/day) | 160 | 97/55/8 | −0.032 | −0.16 | 0.10 | 0.627 | 0.866 |
| PNPLA3 rs738409 | Transferrin (mg/dL/day) | 123 | 72/45/6 | −0.017 | −0.57 | 0.53 | 0.952 | 0.970 |
| PNPLA3 rs738409 | Mean platelet volume (fL/day) | 125 | 74/45/6 | −0.000 | −0.01 | 0.01 | 0.970 | 0.970 |
| CRP rs1205 | Ferritin (ng/mL/day) | 165 | 87/56/22 | 1.151 | −0.97 | 3.27 | 0.285 | 0.866 |
| CRP rs1205 | Transferrin saturation (%/day) | 123 | 62/44/17 | 0.013 | −0.12 | 0.15 | 0.846 | 0.906 |
| CRP rs1205 | Serum iron (µg/dL/day) | 123 | 62/44/17 | −0.080 | −0.58 | 0.42 | 0.750 | 0.866 |
| CRP rs1205 | CRP (mg/L/day) | 160 | 85/53/22 | −0.048 | −0.15 | 0.06 | 0.366 | 0.866 |
| CRP rs1205 | Transferrin (mg/dL/day) | 123 | 62/44/17 | −0.070 | −0.50 | 0.36 | 0.751 | 0.866 |
| CRP rs1205 | Mean platelet volume (fL/day) | 125 | 64/44/17 | −0.001 | −0.01 | 0.01 | 0.787 | 0.875 |

*Linear regression of the Days 8–22 slope on minor-allele count, adjusted for age, sex and continental ancestry proportions; not adjusted for the Day-2 value, a possible mediator of a genetic effect (Methods). q = Benjamini–Hochberg across the 30 locus × index tests; none reaches* $q < 0.05$*. The IL6 rs1800795 dispersion analysis of ferritin velocity is in Fig. 6d.*

**a Exposure counts in the medication cohort (n = 1,086)**

| Exposure | Participants | % of cohort |
| --- | --- | --- |
| Iron multivitamin | 994 | 91.5 |
| Therapeutic iron | 42 | 3.9 |
| Benzodiazepine | 595 | 54.8 |
| NSAID | 592 | 54.5 |
| Glucocorticoid | 270 | 24.9 |
| Folate / B12 | 192 | 17.7 |
| Proton-pump inhibitor | 113 | 10.4 |

**b Velocity ~ exposure + Day-2 value, all 16 tests**

| Marker | Exposure | n | n exposed | Raw P | Baseline-adjusted P (exposure term) | Baseline-term P | q (BH, 16 tests) |
| --- | --- | --- | --- | --- | --- | --- | --- |
| Ferritin | Therapeutic iron | 222 | 25 | 0.008 | 0.031 | $3.2 \times 10^{-110}$ | 0.124 |
| Serum iron | Therapeutic iron | 242 | 13 | 0.389 | 0.003 | $3.5 \times 10^{-81}$ | 0.020 |
| Transferrin saturation | Therapeutic iron | 242 | 13 | 0.245 | $9.6 \times 10^{-4}$ | $1.2 \times 10^{-82}$ | 0.015 |
| CRP | NSAID | 214 | 118 | 0.061 | 0.943 | $2.7 \times 10^{-11}$ | 0.943 |
| White-cell count | NSAID | 521 | 273 | 0.159 | 0.349 | $1.7 \times 10^{-16}$ | 0.465 |
| ESR | NSAID | 213 | 117 | 0.109 | 0.247 | $2.4 \times 10^{-4}$ | 0.395 |
| CRP | Glucocorticoid | 214 | 46 | 0.087 | 0.114 | $1.8 \times 10^{-11}$ | 0.215 |
| White-cell count | Glucocorticoid | 521 | 116 | 0.754 | 0.934 | $1.0 \times 10^{-16}$ | 0.943 |
| ESR | Glucocorticoid | 213 | 46 | 0.124 | 0.101 | $2.7 \times 10^{-4}$ | 0.215 |
| Serum iron | Proton-pump inhibitor | 242 | 30 | 0.436 | 0.024 | $2.6 \times 10^{-80}$ | 0.124 |
| Ferritin | Proton-pump inhibitor | 222 | 31 | 0.019 | 0.603 | $2.2 \times 10^{-109}$ | 0.689 |
| Transferrin saturation | Proton-pump inhibitor | 242 | 30 | 0.447 | 0.105 | $5.3 \times 10^{-81}$ | 0.215 |
| Ferritin | Benzodiazepine | 222 | 153 | $9.2 \times 10^{-5}$ | 0.522 | $1.4 \times 10^{-107}$ | 0.643 |
| Serum iron | Benzodiazepine | 242 | 135 | 0.030 | 0.277 | $1.1 \times 10^{-78}$ | 0.402 |
| Serum iron | Folate / B12 | 242 | 74 | 0.578 | 0.121 | $8.9 \times 10^{-80}$ | 0.215 |
| Ferritin | Folate / B12 | 222 | 116 | 0.152 | 0.096 | $3.6 \times 10^{-110}$ | 0.215 |

Shaded rows: $q < 0.05$. Both are therapeutic iron, and in both the supplemented group declined faster (serum iron and transferrin saturation), the opposite of the direction that would explain normalization by supplementation. The baseline term reaches $P < 10^{-77}$ in every iron-axis model. For ferritin, therapeutic iron was associated with velocity before adjustment (raw $P = 0.008$) and nominally after ($P = 0.031$), but not after correction ($q = 0.12$); therapeutic iron was given preferentially to participants with low admission ferritin (median Day-2 ferritin 58 versus 210 ng/mL, $P = 3 \times 10^{-6}$; Extended Data Fig. 3b).

**Supplementary Table 4 | Medication exposure and confound tests.** First admission per participant. Inpatient administration records (188,607 administrations) cover 1,086 participants; exposure is counted within Day 22. a, Number and percentage of the 1,086 participants given each exposure. b, For each marker–exposure pair, recovery velocity (three-point $\beta_1$ across Days 2, 8 and 22) was regressed on exposure with the marker's Day-2 value as a covariate. The table shows the unadjusted Mann–Whitney P, the P for the exposure term after baseline adjustment, the P for the baseline term, and q (Benjamini–Hochberg across the 16 tests). Shaded rows, $q < 0.05$: both concern therapeutic iron, and in both the treated participants' serum iron and TSAT declined faster, the opposite of the direction that would explain normalization by supplementation.

**Threshold status under alternative threshold definitions (three-draw set, n = 123)**

| Threshold definition | Above at Day 2, n | Above at Day 8, n | Above at Day 22, n | Ferritin only at Day 8, n (% of above) | Both → ferritin only, Days 2 to 8 | Below → above, Days 2 to 8, n |
| --- | --- | --- | --- | --- | --- | --- |
| Primary thresholds | 62 | 34 | 25 | 32 (94%) | 11 of 18 | 0 |
| TSAT > 45% in both sexes | 67 | 35 | 25 | 31 (89%) | 13 of 21 | 0 |
| All thresholds lowered by 10% | 69 | 42 | 29 | 38 (90%) | 17 of 26 | 1 |
| All thresholds raised by 10% | 53 | 30 | 22 | 29 (97%) | 11 of 16 | 2 |

**Supplementary Table 5 | Threshold status at Days 2, 8 and 22 under alternative threshold definitions.** Three-draw set (n = 123). Definitions: the primary sex-specific thresholds (TSAT > 50% in men and > 45% in women; ferritin > 300 and > 200 ng/mL); a TSAT threshold of 45% in both sexes with the primary ferritin thresholds; and all thresholds lowered or raised by 10%. For each definition, the number above threshold on either index at each day, the number and proportion of those above threshold at Day 8 who exceeded only the ferritin threshold (89–97%), the number moving from both thresholds at Day 2 to ferritin only at Day 8, and the number moving from below to above threshold between Days 2 and 8 (0 with the primary thresholds; 0–2 with the alternatives).
